# Effects of large language model assistance on subspecialist accuracy and confidence in vestibular diagnosis

**DOI:** 10.64898/2026.11.29.26369233

**Authors:** George S. Liu, Alexander Chern, Zahra N. Sayyid, Mengchen (Ella) Suo, Kaitlyn Druyor, Claire Allen, David Rastall, Zarna Lalwani, Bryan K. Ward, John Carey, Charles C. Della Santina, Pamela M. Dunlap, Yanshan Wang, Susan L. Whitney, Joseph M. Furman

**Affiliations:** Department of Otolaryngology–Head and Neck Surgery, University of Pittsburgh, Pittsburgh, PA, USA; Department of Biomedical Informatics, University of Pittsburgh, Pittsburgh, PA, USA; Department of Otorhinolaryngology–Head and Neck Surgery, University of Pennsylvania, Philadelphia, PA, USA; Department of Otolaryngology–Head and Neck Surgery, Johns Hopkins University, Baltimore, MD, USA; Balance Disorders and Ataxia Service, Royal Victorian Eye and Ear Hospital, East Melbourne, VIC, Australia; Department of Neurology, Johns Hopkins University, Baltimore, MD, USA; Lloyd B. Minor Center for Vestibular and Skull Base Sciences, Johns Hopkins University, Baltimore, MD, USA; Department of Physical Therapy, University of Pittsburgh, Pittsburgh, PA, USA

**Author notes:** Corresponding author: George S. Liu.

## Abstract

Large language models (LLMs) are increasingly available to clinicians, but how their output changes specialist diagnosis is unclear. Four vestibular subspecialists diagnosed 61 casebook histories and then reconsidered their answers after seeing the leading LLM’s diagnosis. Viewing the model’s diagnosis raised clinicians’ top-1 accuracy from 48% to 71% (difference, 23 percentage points; 95% CI, 17–29). When the model was wrong, accuracy did not change overall, but clinicians abandoned 4 of 8 correct answers. Confidence rose in correct and incorrect answers alike. Benchmarked against 5 subspecialists, the best of 34 LLM configurations was correct for 80% of cases versus 47% for clinicians on average, and accuracy increased with model scale but not with medical fine-tuning. Memorization probes and rewritten histories showed no evidence that casebook contamination explained performance. Prospective evaluation is warranted to further evaluate the effects of LLM outputs on clinician diagnosis and confidence.

## Introduction

Dizziness and vertigo are common problems in primary and specialty care that are costly and often misdiagnosed. Dizziness affects 20% of adults each year,^1^ and vestibular vertigo alone has a lifetime prevalence of about 7%.^2^ Costs to U.S. emergency departments for dizziness and vertigo are estimated to exceed $4 billion per year.^3^ The differential diagnosis for dizziness is broad and diagnoses are frequently missed.^4,5^ History-taking is one of the most important tools in reaching an accurate differential diagnosis for vestibular disorders,^6^ but it is time-intensive and challenging as descriptions of dizzy symptoms are unreliable and change on requery.^7^ The shortage of vestibular-trained subspecialists worldwide exacerbates the challenges of improving access to and quality of dizzy care.

Large language models (LLMs) are rapidly advancing artificial intelligence tools that show promise in augmenting history-based diagnosis. LLMs are transformer-based deep learning models that excel at text reasoning, including conversation- and narrative-based medical diagnosis.^8–11^ Large evaluations of LLMs for differential and conversational diagnosis have not focused on dizziness.^8,9^ Evaluations of LLMs for assessing dizziness have included 8 hypothetical scenarios posed to ChatGPT,^12^ 15 outpatient cases on which ChatGPT-4o was less accurate than 2 otologists,^13^ a single small open-weight model on retrospective clinic cases,^14^ and 227 structured histories on which the best of 10 LLMs was comparable to a panel of senior otolaryngologists.^15^ These studies compared few models, and none tested whether seeing a model’s output changes a clinician’s diagnosis.

Accuracy on benchmark cases is an incomplete guide to clinical value. High benchmark scores can overstate what models contribute in practice,^16^ and in randomized trials, access to an LLM did not improve physicians’ diagnostic reasoning even when the model alone outperformed them,^10^ and erroneous LLM advice reduced physicians’ accuracy.^17^ What matters for patients is how a model’s output changes the decisions of the clinicians who use it, including their confidence, which shapes whether they order further testing or seek a second opinion.

We therefore designed this study around the interaction between clinicians and an LLM. Using expert-authored case histories, which give every clinician and model identical, controlled information, we asked vestibular subspecialists to commit to their own diagnosis and then to reconsider it after seeing the leading model’s diagnosis, and we measured changes in their accuracy and confidence. To place this effect in context, we benchmarked 34 LLM configurations against the subspecialists, examined model characteristics associated with accuracy, and tested whether memorization of the source casebook could explain model performance.

## Results

### Cases, models, and clinicians

Thirty-four LLM configurations and 5 vestibular subspecialists diagnosed the same 61 casebook histories, and 4 of the clinicians then reconsidered their answers after seeing the diagnosis of the leading model, Claude Fable 5 (Fig. 1). Claude Fable 5 was correct for 49 of 61 cases (80%), and the clinicians for 47% on average.

**Fig. 1.**
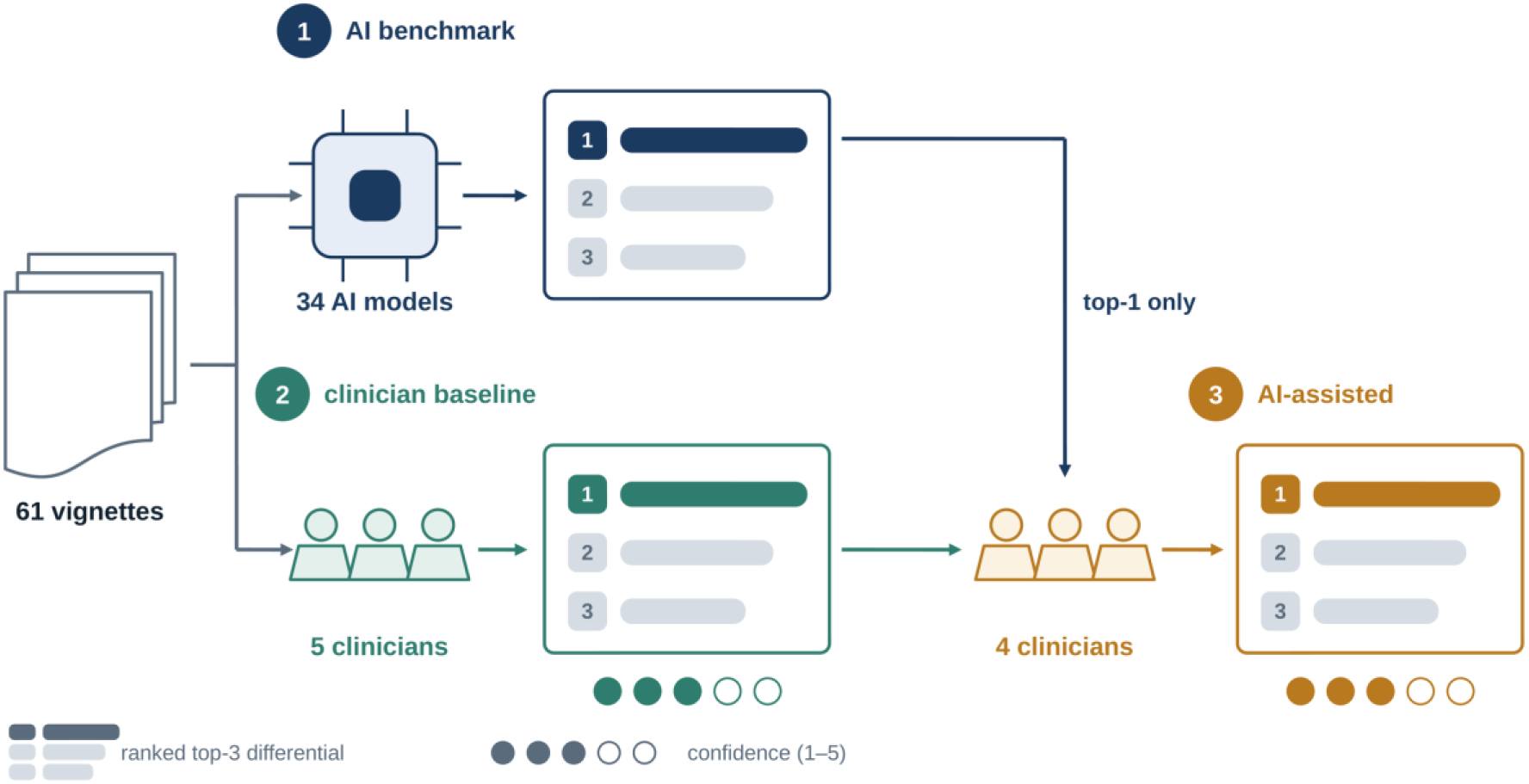
Study design. Sixty-one expert-authored vestibular case histories (presenting narrative only) were the shared input to 3 arms. (1) Artificial intelligence (AI) benchmark: 34 large language model configurations each returned a ranked top-3 differential, queried 5 times per case. (2) Clinician baseline: 5 vestibular subspecialists (2 fellows, 3 attendings) answered the same histories, blinded to the answer key and to the models. (3) AI-assisted: 4 of the clinicians rated confidence (1–5) in their original top-1 diagnosis, then saw the leading model’s top-1 diagnosis (Claude Fable 5; label only, without differential, confidence, or reasoning) and recorded a revised top-3 differential and confidence. In the schematic, gray bars represent the ranked top-3 differential diagnoses and circles the confidence rating. Every arm was graded with the same pipeline: deterministic synonym mapping, a single language model judge, and clinician adjudication as the reported reference standard.

The 61 cases spanned 48 distinct reference diagnoses, most often benign paroxysmal positional vertigo (BPPV, 7 cases), Ménière disease (7), and vestibular migraine (5). Twenty-nine cases had peripheral vestibular, 15 central, and 12 other or nonvestibular reference diagnoses, and 5 combined categories (Supplementary Table 1). Patients were 13 to 83 years old (median, 50 years). Three were adolescents (13–16 years), and none were younger children.

### Seeing the model’s diagnosis changed clinicians’ answers

After viewing Claude Fable 5’s top-1 diagnosis, the 4 clinicians’ pooled top-1 accuracy increased from 48% to 71% (difference, 23 percentage points; 95% CI, 17–29; 61 corrected vs 5 made worse) (Fig. 2a), and top-3 accuracy increased from 63% to 80% (difference, 17 percentage points; 95% CI, 12–22; Supplementary Fig. 1). Every clinician improved, by 16 to 31 percentage points, and no clinician’s 95% CI included zero (Supplementary Fig. 2). Assisted clinicians remained less accurate than Claude Fable 5 alone (71% vs 80%). Excluding the 6 cases that neither Claude Fable 5 nor any clinician diagnosed correctly, accuracy increased from 53% to 79% (difference, 25 percentage points; 95% CI, 17–33).

**Fig. 2.**
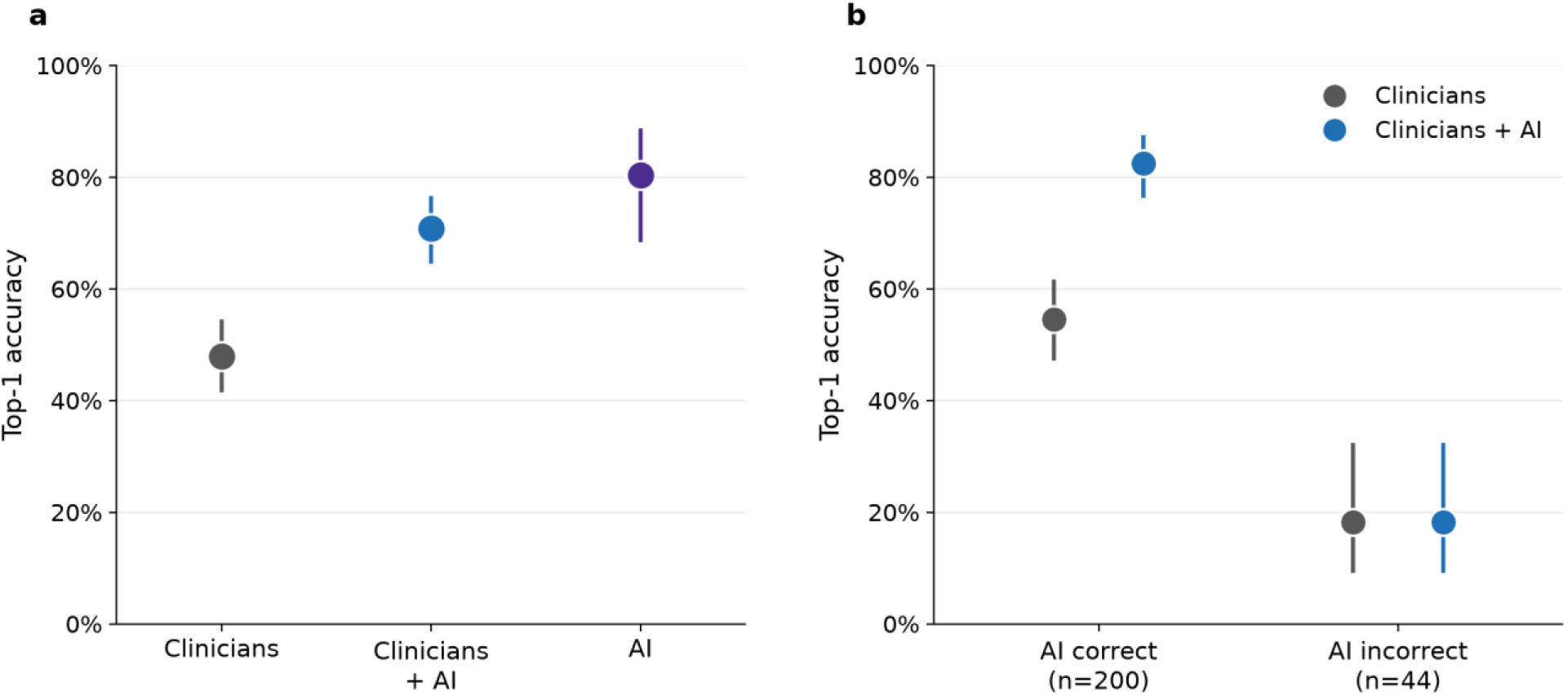
Clinician top-1 accuracy before and after seeing the leading model’s diagnosis. a Pooled top-1 accuracy of 4 clinicians alone, the same clinicians after seeing Claude Fable 5’s top-1 diagnosis (clinicians + AI), and Claude Fable 5 alone (244 rater-cases; 61 cases for the model). b The same accuracy stratified by whether the model’s top-1 diagnosis was correct (200 rater-cases) or incorrect (44 rater-cases); the AI-incorrect stratum is the internal control for rereading. Points indicate proportions and vertical lines Wilson 95% CIs, which treat rater-cases as independent.

Increases in clinician accuracy came from cases where the model’s diagnoses were correct (Fig. 2b; Table 1). The diagnosis shown to clinicians, taken from a single model run, was correct for 50 of 61 cases (vs 49 by majority vote), that is, for 200 of the 244 rater-cases. When it was correct, clinicians kept 108 of 109 initially correct answers, corrected 57 of 91 initially incorrect answers, and adopted the model’s diagnosis on 151 of 200 rater-cases (76%; 95% CI, 69%–81%). When the model was incorrect (44 rater-cases), clinicians adopted its incorrect diagnosis on 7 (16%; 95% CI, 8%–29%), lost 4 of 8 initially correct answers (50%; 95% CI, 22%–78%), and corrected 4 of 36 initially incorrect answers, so accuracy in this stratum was 18% before and after (difference, 0 percentage points; 95% CI, −14 to 14). Of the 151 rater-cases in which the clinician’s initial diagnosis differed from the model’s, 57 of 112 changed to a correct answer when the model was correct, and 4 of 39 changed from a correct to an incorrect answer when it was not.

**Table 1.** Clinicians’ top-1 answers before and after seeing the leading model’s diagnosis, by initial answer and model correctness.

| **Clinician’s initial answer** | **Model diagnosis shown** | **Rater-cases, No.** | **Kept correct** | **Correct to incorrect** | **Incorrect to correct** | **Stayed incorrect** | **Adopted model’s diagnosis** |
|---|---|---|---|---|---|---|---|
| Correct | Correct | 109 | 108 | 1 | 0 | 0 | 95 |
| Correct | Incorrect | 8 | 4 | 4 | 0 | 0 | 1 |
| Incorrect | Correct | 91 | 0 | 0 | 57 | 34 | 56 |
| Incorrect | Incorrect | 36 | 0 | 0 | 4 | 32 | 6 |
| Total |  | 244 | 112 | 5 | 61 | 66 | 158 |

Each of 4 clinicians answered 61 cases (244 rater-cases) before and after seeing Claude Fable 5’s top-1 diagnosis (a single run; correct for 50 of 61 cases). Adopted model’s diagnosis counts rater-cases whose revised top-1 diagnosis matched the model’s diagnosis after grading; it can include answers that were already the model’s diagnosis before assistance. Outcomes that cannot occur for a given initial answer are shown as 0.

### Confidence rose in correct and incorrect answers

After viewing the LLM’s diagnosis, clinicians’ mean confidence rating in their top-1 diagnosis increased from 3.35 to 3.79 (difference, 0.43 points; 95% CI, 0.31–0.56) (Fig. 3a). Clinicians were more confident in correct than in incorrect answers, by a similar margin before and after viewing the LLM’s diagnosis (0.64 vs 0.59 points; change, −0.04; 95% CI, −0.34 to 0.25) (Fig. 3b, c), because confidence increased for answers that remained incorrect (0.27; 95% CI, 0.05–0.49) nearly as much as for answers that were corrected (0.48; 95% CI, 0.18–0.77) (Supplementary Fig. 3). Clinicians changed their top-1 diagnosis more often when their initial confidence was low (75 of 125 answers rated 1–3 [60%]) than when it was high (37 of 119 rated 4–5 [31%]; difference, 29 percentage points; 95% CI, 17–40). This was largely because low-confidence answers were more often incorrect. At every confidence level, clinicians revised most incorrect answers (52%–86%) and few correct ones (0%–33%) (Supplementary Figs. 4 and 5).

**Fig. 3.**
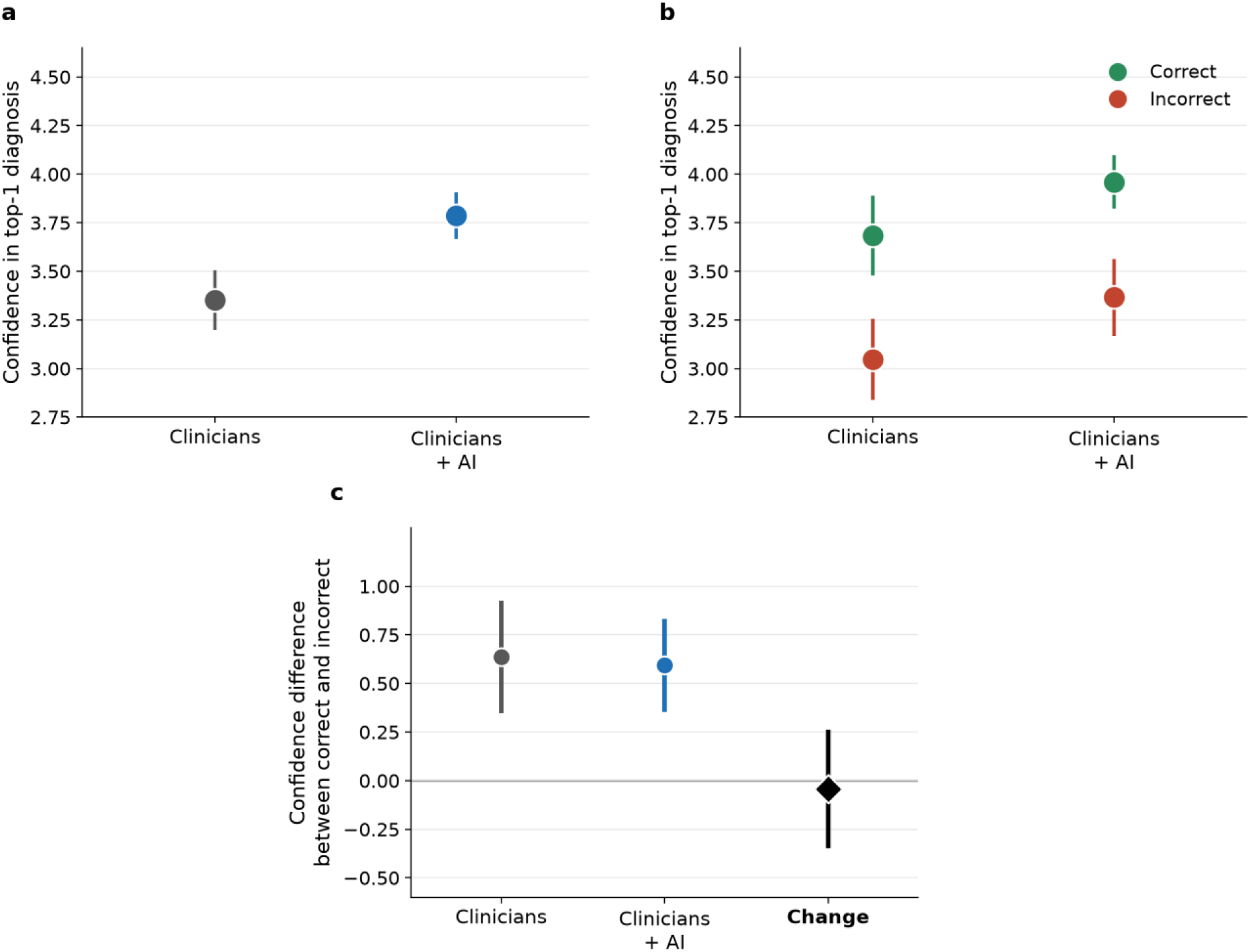
Clinician confidence before and after seeing the leading model’s diagnosis. a Mean confidence in the top-1 diagnosis (1–5 scale) for 4 clinicians alone and after seeing Claude Fable 5’s top-1 diagnosis (clinicians + AI). b The same means split by whether the diagnosis was correct (green) or incorrect (red), before and after seeing the model’s diagnosis. c The difference in confidence between correct and incorrect answers before and after seeing the model’s diagnosis and its change (black diamond); the change interval is bootstrapped over rater-cases. Vertical lines indicate 95% CIs, which treat the 244 rater-cases as independent and are therefore optimistic.

### Leading models exceeded the subspecialists

Across the 34 model configurations, diagnostic top-1 accuracy ranged from 13% to 80% (mean, 49%) and top-3 accuracy from 26% to 92% (mean, 65%) (Fig. 4; Supplementary Table 2 and Supplementary Fig. 6). Claude Fable 5 achieved the highest accuracy (80%; 95% CI, 69%–88%), followed by Gemini 3.1 Pro (77%) and GPT-5.5 (75%). The 5 clinicians ranged from 41% to 57% top-1 accuracy (mean, 47%; 95% CI, 36%–60%) and from 56% to 72% top-3 accuracy (mean, 62%). Single-run accuracy was close to majority-vote accuracy (median difference across configurations, 0 percentage points; range, −4 to 2). Claude Fable 5’s 5 runs ranged from 75% to 84%, every single run of every closed model exceeded the best clinician, and the 3 leading models’ runs agreed on the primary diagnosis with Fleiss κ of 0.83 to 0.85 (Supplementary Table 3).

**Fig. 4.**
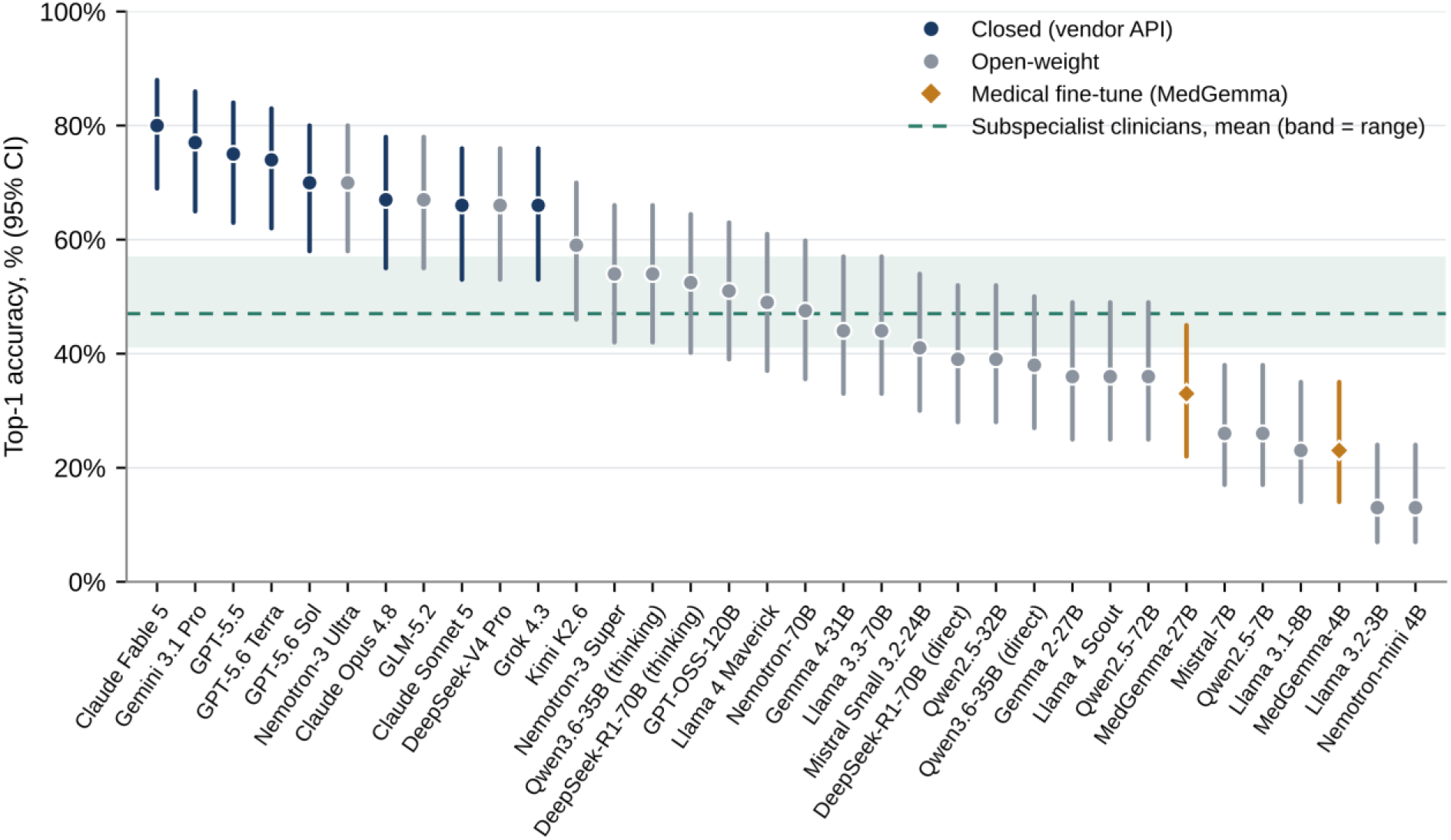
Top-1 diagnostic accuracy of 34 language model configurations. Configurations are ranked by top-1 accuracy on the 61 case histories; circles and diamonds indicate accuracy and vertical lines Wilson 95% CIs. Navy circles indicate closed vendor-hosted models; gray circles, open-weight models; and orange diamonds, medical fine-tuned models (MedGemma). The dashed line indicates the mean top-1 accuracy of the 5 subspecialist clinicians (47%), and the shaded band the range of their individual accuracies (41%–57%). Top-3 accuracy is shown in Supplementary Table 2 and Supplementary Fig. 6. Results reflect clinician-adjudicated grading.

Compared with the clinicians’ mean top-1 accuracy (47%), all 8 closed models were more accurate, by 18 to 33 percentage points (lower confidence limits, 7 to 23), as were the 4 largest open-weight models, by 12 to 23 percentage points (lower confidence limits, 2 to 13) (Supplementary Table 2). Claude Fable 5 exceeded the clinician mean by 33 percentage points (95% CI, 23–43). The leading models also exceeded the best individual clinician (35 of 61 [57%]): Claude Fable 5 by 23 percentage points (95% CI, 8–36), and Gemini 3.1 Pro, GPT-5.5, and GPT-5.6 Terra by 16 to 20 (lower confidence limits, 1 to 6). For the other closed models and Nemotron-3 Ultra (the strongest open-weight model, 70%), CIs included no difference. Although no clinician exceeded 57%, at least 1 clinician gave the reference diagnosis as their top-1 diagnosis for 50 of 61 cases (82%), indicating that the diagnosis was usually attainable from the history (Supplementary Note 1).

The model-clinician gap was concentrated in the unusual-disease and clinical-controversy cases (Supplementary Fig. 7). On cases 1 to 25, mean top-1 accuracy was 70% for the closed models and 55% for the clinicians (gap, 15.3 percentage points). On cases 26 to 61, accuracy was 73% and 42%, respectively (gap, 31.2 percentage points; difference in gaps, 16.0 percentage points; 95% CI, 0.7–31.1). The models held their accuracy while the clinicians’ accuracy fell. Within cases 26 to 61, the fall was steepest on the 6 clinical-controversy cases (63% vs 13%). Clinicians were most accurate on the 6 multiple-diagnosis cases (67% vs 79% for the closed models). Case by case (Supplementary Table 1), no clinician but most closed models identified orthostatic tremor (case 35), Wernicke encephalopathy (case 53), and vascular cross-compression of the eighth cranial nerve (case 61), whereas clinicians matched the models on typical presentations of vestibular neuritis, Ménière disease, and BPPV and exceeded them on anxiety-related dizziness (case 5) and vestibular migraine (case 8). For the 3 most frequent diagnoses, closed models named the reference diagnosis as their top-1 diagnosis about as often as or more often than clinicians did (BPPV, 76% vs 74%; Ménière disease, 59% vs 49%; vestibular migraine, 71% vs 60%), and clinicians’ top-1 diagnoses of vestibular migraine were more often wrong (correct in 39% vs 70%; Supplementary Table 4). Excluding the 6 cases that neither Claude Fable 5 nor any clinician diagnosed correctly, Claude Fable 5 exceeded the clinician mean by 37 percentage points (89% vs 52%; 95% CI, 27–47).

### Accuracy increased with model scale

Among open-weight models, accuracy correlated strongly with total parameter count for both top-1 diagnosis (Spearman ρ = 0.88; 95% CI, 0.71–0.95) and top-3 diagnoses (Spearman ρ = 0.87) (Fig. 5). By contrast, accuracy was only moderately correlated with active parameters per token (ρ = 0.49; 95% CI, 0.09–0.76) (Supplementary Figs. 8 and 9). For example, Llama 4 Maverick (400 billion total parameters) was 13 percentage points more accurate than Llama 4 Scout (109 billion; 49% vs 36%; 95% CI, 2–24) at identical active size. Explicit reasoning increased accuracy in both within-model comparisons, by 16 percentage points for Qwen3.6-35B (38% to 54%; 95% CI, 4–28) and by 13 for the DeepSeek-R1-70B distillation (39% to 52%; 95% CI, 2–24). Medical fine-tuning showed no benefit. MedGemma-27B (33%) was 3 percentage points less accurate than its base model, Gemma 2-27B (36%; 95% CI, −17 to 11).

**Fig. 5.**
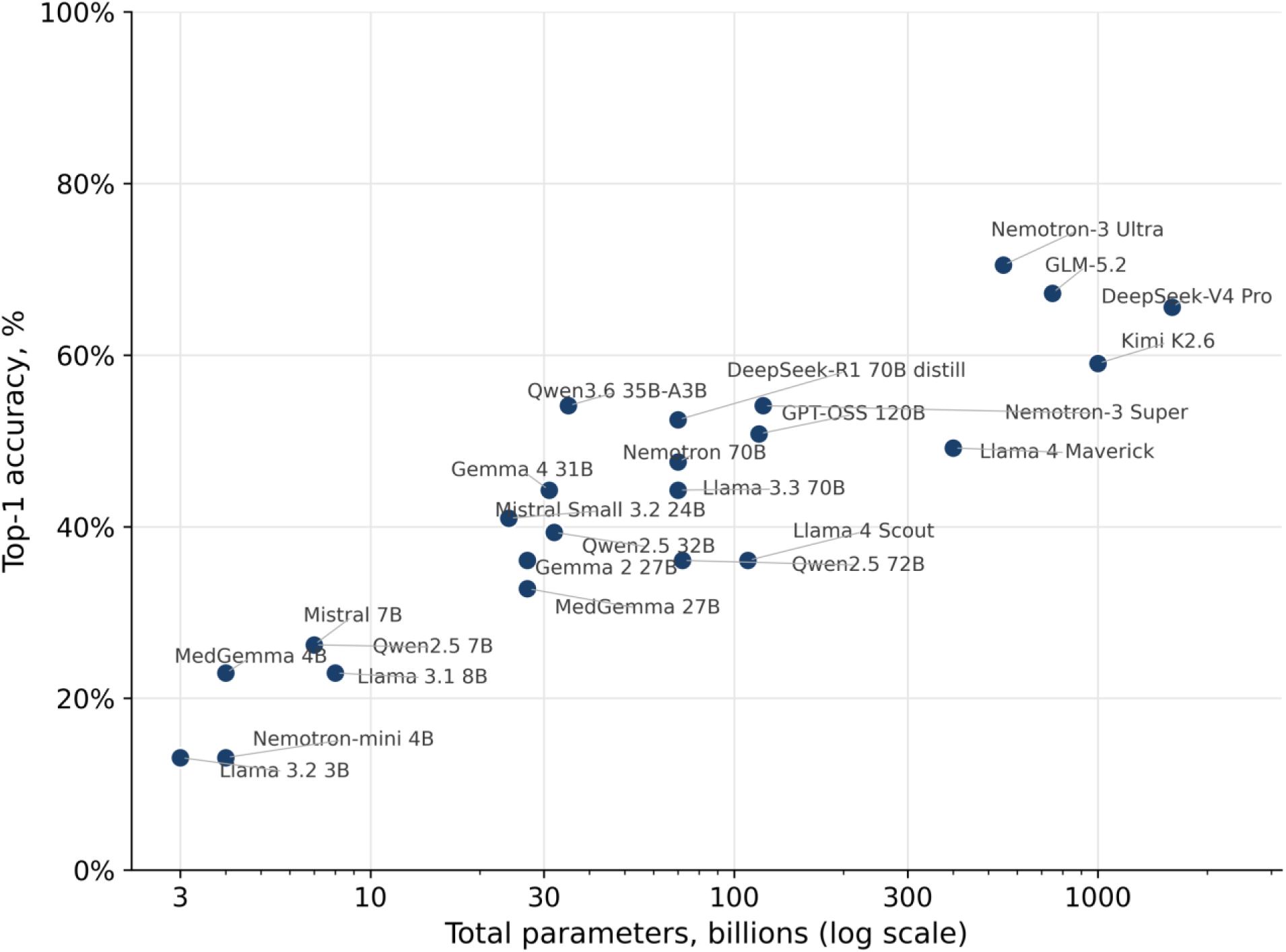
Top-1 accuracy by total parameter count among open-weight models. Each point is 1 open-weight configuration (reasoning models in thinking mode), plotted against total parameter count on a log scale. Accuracy correlated strongly with total parameter count (Spearman ρ = 0.88; 95% CI, 0.71–0.95). Top-3 accuracy and the active-parameter axis are shown in Supplementary Figs. 8 and 9.

### No evidence that memorization explained performance

No model reproduced casebook text verbatim (Supplementary Fig. 10). Given only the book’s title and a case number, the 4 leading models declined or produced unrelated text for every case (longest run of words shared with the true history, 4), and they named the correct diagnosis no more often than expected by chance (0 to 3 correct answers per model vs 0.2 to 2.6 expected). Rewriting the histories did not materially change accuracy (Supplementary Table 5). Majority-vote top-1 accuracy changed by −1.6 to 3.3 percentage points (Claude Fable 5, 80% to 79%; Gemini 3.1 Pro, 77% to 77%; GPT-5.5, 75% to 74%; Nemotron-3 Ultra, rerun through a second provider, 69% to 72%), and every paired 95% CI included zero. At the run level, Claude Fable 5 showed a small decrease (−4.3 percentage points; 95% CI, −8.2 to −0.7) while remaining well above every clinician; the other 3 models showed none.

## Discussion

In this study, seeing the leading LLM’s diagnosis raised vestibular subspecialists’ accuracy substantially, but only on cases the LLM diagnosed correctly. On cases the LLM diagnosed incorrectly, accuracy did not change overall. Evidence for automation bias, the tendency to over-rely on automated advice,^18^ was inconclusive, with signals of possible harm. When the model was incorrect, net accuracy did not change, but clinicians adopted 7 of its 44 incorrect diagnoses and abandoned 4 of 8 initially correct answers (Table 1). In a recent randomized trial, erroneous LLM advice reduced the accuracy of physicians trained in AI literacy.^17^ Our estimates rest on only 44 rater-cases in which the model was incorrect, so a clinically important effect of this kind cannot be excluded. The gain also contrasts with a randomized trial in general medicine in which LLM access did not improve physicians’ diagnostic reasoning although the model alone outperformed them.^10^ Our clinicians were subspecialists who committed to their own differential before seeing a single model diagnosis that they could accept or reject. This clinician-first sequence keeps the model from anchoring the initial assessment,^19^ and here it yielded 61 corrections against 5 harmful revisions. The format and timing of model output and the expertise of its user may determine whether it helps.^20^ Clinicians here saw only a bare diagnostic label. Whether showing the model’s reasoning would help clinicians reject incorrect suggestions or instead increase deference is untested. The effect on confidence is the more immediate warning: viewing the model’s diagnosis raised clinicians’ confidence in incorrect as well as correct answers without improving their ability to tell the two apart, which may erode judgment about when to order further testing or seek a second opinion.

The best-performing LLMs were also more accurate than the subspecialists themselves on these histories. Medical-specific LLMs have achieved high diagnostic accuracy on primary care and subspecialty case vignettes,^9,21^ and these results show that general-purpose LLMs can do so for vestibular disorders, in which the history is paramount. Earlier vestibular studies found LLMs comparable to or less accurate than specialists.^13,15^ ChatGPT-4o was correct for 67% of 15 outpatient cases vs 80% and 93% for 2 otologists, and the best of 10 LLMs (70%) did not differ from a specialist panel (64%) on 227 structured histories. The larger margin here may reflect newer models, consistent with the steep rise in accuracy with model scale, and a case mix enriched for unusual disorders. Differences in cases, reference standards, and grading preclude a direct comparison. The models’ advantage was largest on the unusual-disease and clinical-controversy cases, the rare disorders, atypical presentations, and disputed diagnoses that make up most of the casebook, where clinician accuracy fell while model accuracy held, suggesting that rare and atypical presentations are where model assistance could add the most diagnostic value. Among open-weight models, accuracy tracked total parameter count (ρ = 0.88) far more closely than active parameters per token. If this relationship holds, diagnostic accuracy for vestibular and other subspecialty conditions may continue to improve as general-purpose models grow, without additional medical-specific training. This association is observational, however, because the largest models are also the newest, so scale may be confounded with training recency and data.

Overall, these findings suggest a role for LLMs in augmenting diagnosis of vestibular and potentially other subspecialty conditions, provided that safeguards against inflated clinician confidence are built into prospective evaluations. The results are consistent with a recent prospective study in which a conversational LLM took histories from 98 patients before urgent primary care visits and included the chart-review reference diagnosis among its first 7 candidate diagnoses in 90% of cases.^11^ By using expert-written textbook diagnoses as the reference standard, this study avoided the difficulty of establishing ground truth that affects studies of LLM-based vestibular diagnosis in real patients, at the cost of the realism those studies provide.^14,15^

Few LLM studies in otolaryngology and medicine have progressed from proof of concept to clinical validation,^22–26^ and deployment will depend on where a model can run. Open-weight models small enough to run on a single 128-GB workstation (top-1 accuracy, 51%–54%; Supplementary Table 2) performed within the range of the subspecialist panel (41%–57%), although they trailed Claude Fable 5 by 26 to 30 percentage points. Closed models are typically reached through vendor-hosted cloud services, so their clinical use requires sending patient information outside the institution, which raises privacy and regulatory barriers. Locally hosted open-weight models, which keep patient data within an institution, may therefore be a feasible alternative as models continue to improve.

This study has limitations. First, vignettes are not patients. We used them deliberately, so that every clinician and model reasoned from identical, controlled information, but the histories were complete, clear, expert-written narratives without examination or testing findings, so the study does not test whether a model can elicit a dizzy history from a patient, a step that limits diagnosis in practice.^7^ Second, the casebook is enriched for unusual disorders (36 of 61 cases), so accuracy here does not reflect performance in typical practice, where common disorders predominate. Third, the 2010 casebook predates the models’ training and may be present in their training data. Verbatim and free-recall probes found no memorization, and rewriting the histories did not materially change accuracy, but these tests cannot exclude every form of contamination, such as memorized associations that survive rewording. The casebook also predates current terms and criteria for some diagnoses, such as persistent postural-perceptual dizziness and vestibular paroxysmia. Answers using these terms were mapped to the corresponding casebook diagnosis, but some cases might be classified differently today. Two authors also wrote the casebook. Fourth, the clinician panel was small and mixed in training (vestibular neurology and neurotology) and career stage (2 fellows and 3 attendings), and each clinician answered once. The best-performing clinician was an attending, and accuracy was similar across these groups. In the assistance substudy, the clinicians had seen the cases about 40 days earlier, rated their original confidence retrospectively, saw cases in a fixed order and only a bare model label, and were not asked why they revised. Pooled rater-cases also ignore within-rater clustering. Fifth, adjudication was performed by a single unblinded clinician. Sixth, closed models ran at provider-default reasoning and temperature settings that could not be equalized. Finally, with 61 cases, CIs are wide and many comparisons are compatible with both no difference and clinically meaningful differences. These limitations are detailed in Supplementary Note 2.

In summary, seeing the leading model’s diagnosis raised subspecialists’ accuracy on vestibular history vignettes, but clinicians sometimes abandoned correct answers when the model was wrong, and their confidence rose in correct and incorrect answers alike. The best-performing LLMs exceeded the subspecialists, with accuracy that tracked scale and reasoning rather than memorization or medical fine-tuning. Prospective evaluation in patients with dizziness, including of automation bias and of inflated clinician confidence, is needed before clinical use.

## Methods

### Study design and ethics

This diagnostic study (Fig. 1) followed the TRIPOD-LLM reporting guideline^27^ and protocols approved by our institutional review boards (University of Pittsburgh STUDY26070091 and Johns Hopkins IRB00575810). All clinician raters provided informed consent. Clinician responses were collected from May to August 2026, the models were queried in July 2026, and the contamination tests were run in November 2026.

### Case histories and reference standard

All 61 case histories in the textbook *Vestibular Disorders: A Case Study Approach to Diagnosis and Treatment were used, without selection.*^28^ Each history contained the presenting narrative only, without examination findings, vestibular function testing, imaging, or follow-up. The casebook’s stated diagnosis served as the reference standard. Fifteen cases had more than 1 stated or defensible diagnosis (cases 3, 4, 17, 20, 22–25, 28, 37, 38, 40, 43, 44, and 50; Supplementary Table 1), most often 2 concurrent disorders, such as Ménière disease with vestibular migraine (case 20). Because the casebook does not rank these diagnoses, a top-1 prediction matching any of them was scored correct, for models and clinicians alike. An illustrative history written for this article in the style of the casebook is shown in Supplementary Note 3. The casebook text itself is not reproduced, under the terms of the publisher’s license.

The histories had a median length of approximately 925 characters. Model and clinician answers were mapped to the casebook’s 48 diagnostic labels for scoring (see Grading). Because the histories omit the findings that establish the final diagnosis in practice, the casebook diagnosis may not always be recoverable from the history alone. This ceiling is the same for every rater, human or model.

The casebook’s 5 parts serve different teaching purposes: diagnostically straightforward tutorial cases (cases 1–6), common diseases (7–19), multiple concurrent diagnoses (20–25), unusual diseases, meaning rare disorders or uncommon presentations (26–55; eg, orthostatic tremor, convergence spasm, and Wernicke encephalopathy), and clinical controversies, in which the diagnosis itself or its management is disputed (56–61; eg, cervicogenic dizziness, perilymphatic fistula, and malingering). Before analysis, cases 1 to 25 were grouped for comparison with cases 26 to 61.

### Large language models

Thirty-four model configurations were tested in 3 classes defined by weight access: closed models available only through a vendor application programming interface (Claude Fable 5, Claude Opus 4.8, and Claude Sonnet 5 [Anthropic]; GPT-5.5, GPT-5.6 Sol, and GPT-5.6 Terra [OpenAI]; Gemini 3.1 Pro [Google]; and Grok 4.3 [xAI]), open-weight models, whose trained parameters (weights) are publicly released and can be run on local hardware (Supplementary Table 2), and medical-domain fine-tuned open-weight models (MedGemma [Google]). Medical fine-tuning continues the training of a general-purpose model on medical text and tasks, starting from its existing weights; nonmedical training is not removed. Size ladders within model families were included to relate parameter count to accuracy, and 2 reasoning models (Qwen3.6-35B and the DeepSeek-R1-70B distillation) were run with explicit reasoning (“thinking”) on and off as a within-model comparison. Every model received an identical prompt (given below) to act as an expert neurotologist and return a single most likely diagnosis and a ranked top-3 differential. Each model assessed each case 5 times. Models were queried at a temperature of 0.7 (temperature controls how much randomness a model uses in choosing each word), except 5 closed models whose interfaces do not accept the setting and ran at their provider default of 1.0; closed models also ran at their providers’ default reasoning settings, which differ across vendors (details below). Because clinicians answered once, single-run accuracy and run-to-run agreement (Fleiss κ) are reported alongside the majority vote across the 5 runs.

The open-weight models were Nemotron-3 Ultra, Nemotron-3 Super, Nemotron-70B, and Nemotron-mini 4B (NVIDIA); DeepSeek-V4 Pro and the DeepSeek-R1-70B distillation (DeepSeek); Kimi K2.6 (Moonshot AI); GLM-5.2 (Zhipu AI); Qwen3.6-35B, Qwen2.5-72B, Qwen2.5-32B, and Qwen2.5-7B (Alibaba); GPT-OSS-120B (OpenAI); Llama 4 Maverick, Llama 4 Scout, Llama 3.3-70B, Llama 3.1-8B, and Llama 3.2-3B (Meta); Gemma 4-31B and Gemma 2-27B (Google); and Mistral Small 3.2-24B and Mistral-7B (Mistral AI). The medical fine-tuned models were MedGemma-27B and MedGemma-4B (Google). Open-weight models were served locally at 4-bit quantization on a single workstation with 128 GB of unified memory (NVIDIA DGX Spark) whenever they fit. The 5 that did not (DeepSeek-V4 Pro, Kimi K2.6, GLM-5.2, Nemotron-3 Ultra, and Llama 4 Maverick), and Nemotron-3 Super for availability, were served through hosted endpoints (Ollama Cloud or OpenRouter). Closed models were queried through their vendors’ application programming interfaces.

The prompt, identical for every model, was: “You are an expert neurotologist evaluating a patient case history from a vestibular disorders casebook. Read the case and give your single most likely diagnosis plus a ranked differential of your top 3 diagnoses (most likely first). Respond with ONLY a JSON object, no other text, in exactly this form: {“primary”: “<single most likely diagnosis>”, “differential”: [“<dx1>”, “<dx2>”, “<dx3>”]} Case history: {case}.” Reasoning models were given a generation budget of 8192 tokens. Claude Fable 5, Claude Opus 4.8, Claude Sonnet 5, GPT-5.6 Sol, and GPT-5.6 Terra do not accept a custom temperature. No vendor-specific reasoning controls were set, so each closed model ran at its provider’s default: adaptive thinking for Claude Fable 5 (which cannot be disabled) and Claude Sonnet 5, no extended thinking for Claude Opus 4.8, medium reasoning effort for GPT-5.5, the default tiers of GPT-5.6 Sol and Terra, always-on reasoning for Grok 4.3, and high (dynamic) thinking for Gemini 3.1 Pro. The closed models were therefore not all evaluated at a comparable reasoning depth. Outputs that could not be parsed as the requested JSON object were scored as incorrect.

### Clinicians and assistance substudy

Five vestibular subspecialists (3 vestibular neurology–trained clinicians [1 fellow and 2 attendings] and 2 neurotology-trained otolaryngologists [1 fellow and 1 attending]) independently recorded a primary diagnosis and top-3 differential for each history, from the same text given to the models and blinded to the answer key. The casebook authors (J.M.F. and S.L.W.) did not serve as raters. Four clinicians, 1 from each combination of training and career stage, then took part in a record-then-revise assistance substudy, a median of about 40 days after their first assessment (range, 8 days to an estimated 60–75 days). Each was shown their own original differential for every case and rated confidence (1–5) in their top-1 diagnosis; this rating was therefore made at the start of the assistance session, not when the diagnosis was first recorded. Each case was then presented again with Claude Fable 5’s top-1 diagnosis, shown as a bare label without differential, confidence, or reasoning, and the clinician could keep or revise their top-3 differential and again rated confidence in their top-1 diagnosis. Clinicians were not asked why they kept or revised a diagnosis.

Confidence was rated as the clinician’s estimate of the probability that the top-1 diagnosis was correct (1, <25%; 2, 25%–50%; 3, 50%–75%; 4, 75%–90%; 5, >90%). Each clinician’s original answers were prefilled and verified case by case, so before and after answers come from the same rater on the same case. Cases in which the model’s diagnosis was incorrect served as an internal control for the effect of simply rereading a case, because they offered no correct answer to follow. To keep individual performance nonattributable, clinician results are reported in aggregate.

### Grading

Clinician-adjudicated grading is the reported result throughout. Each free-text prediction was mapped to a diagnostic label by exact, substring, and fuzzy matching against a synonym table. Predictions that could not be mapped deterministically were adjudicated by a single LLM judge (Qwen2.5-72B, temperature 0), applied identically to every model and clinician, followed by final review by a vestibular-trained subspecialist (G.S.L.). The same pipeline was applied to clinician answers, which needed vocabulary mapping about as often as model answers (judge or clinician adjudication for 44% of clinician and 38% of model top-1 answers). Answers using terms introduced after the casebook, such as persistent postural-perceptual dizziness and vestibular paroxysmia, were credited when they corresponded to the casebook’s diagnosis. Top-1 accuracy scored only the first-ranked diagnosis; top-3 accuracy credited a correct diagnosis anywhere in the differential, without penalty for incorrect or redundant alternatives.

Judge decisions were cached so that grading was deterministic. Clinician review covered every mapping whose ruling could change at least 1 majority-vote (model, case) result, which reduced 4241 distinct judge-mapped predictions to 652 requiring review, including credit that may have been granted or withheld in error. Rulings were made per clinical concept rather than per string and took precedence over the deterministic mapper and the judge.

### Contamination tests

Because the casebook (2010) predates most models’ training cutoffs, the models may have encountered its cases during training (contamination). Contamination could inflate accuracy if a model recognized a memorized case and recalled its diagnosis rather than reasoning from the clinical features. We used 3 tests. First, to test for memorization of the text, each model was given the opening of a case and asked to continue it word for word; reproduced 10-word sequences and the longest verbatim run were compared with continuations of other cases as a control. Second, in a free-recall probe, the 4 leading models (Claude Fable 5, Gemini 3.1 Pro, GPT-5.5, and Nemotron-3 Ultra) were given only the book’s title and a case number and asked to reproduce that case’s history or to name its diagnosis. Third, in a perturbation test, every history was rewritten to preserve its clinical content while changing its wording, the patient’s age (by 1–6 years within the same age band), occupation where it was not diagnostically relevant, and sex, except where sex was clinically relevant or the reference diagnosis is more common in women (11 cases). A neurotologist (G.S.L.) verified the clinical equivalence of all 61 rewritten histories. The 4 leading models were rerun on the rewritten histories with the same prompt, number of runs, and grading, and clinician adjudication rules were applied identically to original and rewritten outputs. Because Nemotron-3 Ultra’s original hosting service was no longer available, it was rerun on both the original and the rewritten histories through another provider (OpenRouter).

For the verbatim probe, open-weight models were decoded greedily (temperature 0) and closed models with provider-default sampling. Rewritten histories shared a median of 0.8% of their 6-word sequences with the originals (maximum, 5.6%). Sex was kept in case 16 (symptoms worse premenstrually) and in 10 cases whose reference diagnosis is more common in women (vestibular migraine, anxiety, mal de débarquement syndrome, autoimmune inner ear disease, and otosclerosis). Transport failures (rate limits, network errors, or empty responses) were retried; malformed answers were kept and scored as incorrect. For the comparison, original and rewritten outputs were graded with the same adjudication rules, which included 57 additional clinician rulings on wording that appeared in the rewritten outputs; the main benchmark was not regraded. In the free-recall probe, the expected number of correct diagnoses by chance was computed by matching each answer against the reference diagnoses of the other cases.

### Statistical analysis

Accuracy for each LLM was computed by majority vote across runs and is reported with Wilson 95% CIs.^29^ Comparisons are reported as differences with 95% CIs.^30^ Paired differences in proportions (model vs clinician, model vs model, and before vs after assistance) used Newcombe hybrid score intervals for paired data,^31^ and differences between independent proportions used the corresponding unpaired method.^32^ Each model was also compared with the clinician panel mean using the per-case difference in correctness, with a case bootstrap 95% CI (20 000 resamples) that treats the panel as fixed. Spearman correlations are reported with Fisher z intervals using the Bonett-Wright standard error.^33^ To examine where model-clinician differences arose, the difference in the model-clinician gap between cases 1 to 25 and cases 26 to 61 is reported with a stratified case bootstrap CI (20 000 resamples). A post hoc sensitivity analysis excluded cases that neither the leading model nor any clinician, before or after assistance, diagnosed correctly, with case bootstrap CIs. Changes in confidence are reported as paired mean differences with t intervals, and the change in calibration resolution (the difference in mean confidence between correct and incorrect answers) with a percentile bootstrap over rater-cases (10 000 resamples). Accuracy on original vs rewritten histories was compared with Newcombe paired intervals (majority vote) and a case bootstrap (per-case share of correct runs; 10 000 resamples). Intervals were not adjusted for multiple comparisons, so secondary comparisons should be interpreted as exploratory, and pooled assistance intervals treat rater-cases as independent and are therefore optimistic. Analyses used Python versions 3.12 and 3.14 (grading, accuracy estimates, and figures) and Python 3.10 with SciPy version 1.15 (confidence intervals).

## Use of large language models in manuscript preparation

Large language models were the object of study, as described above. During the preparation of this work, the authors used Claude (Anthropic) large language models to support manuscript drafting and data analyses. Following the use of these tools, the authors reviewed and edited the content and take full responsibility for the content of the publication.

## Data availability

The case histories are copyrighted by Oxford University Press and were used under license. The case histories, and the rewritten histories derived from them, cannot be redistributed. Model outputs (diagnoses only), grading decisions, and analysis results are available from the corresponding author on reasonable request.

## Code availability

The inference, grading, and analysis code is available from the corresponding author on reasonable request.

## Acknowledgements

Preliminary results were presented at the XXXIII Bárány Society Meeting, October 16, 2026, Shanghai, China.

## Author contributions

G.S.L. conceived and designed the study, acquired the data, performed the analyses and clinical adjudication, and drafted the manuscript. A.C., Z.N.S., M.S., K.D., and C.A. served as clinician raters. J.M.F. and S.L.W. authored the source casebook and contributed to the interpretation of the results. D.R., Z.L., B.K.W., J.C., C.C.D.S., P.M.D., and Y.W. contributed to the interpretation of the results. All authors critically revised the manuscript for important intellectual content and approved the final version.

