## Supplementary Information for "Effects of large language model assistance on subspecialist accuracy and confidence in vestibular diagnosis"


#### Contents


Supplementary Fig. 1. Clinician Top-3 Accuracy Before and After Seeing the Leading Model’s Diagnosis

Supplementary Fig. 2. Per-Clinician Results of the Assistance Study

Supplementary Fig. 3. Change in Clinician Confidence by Diagnostic Outcome

Supplementary Fig. 4. Revision of the Top-1 Diagnosis by Prior Confidence

Supplementary Fig. 5. Clinician Accuracy After Assistance by Initial Answer and Model Correctness

Supplementary Fig. 6. Top-1 and Top-3 Accuracy of All 34 Model Configurations

Supplementary Fig. 7. Diagnostic Accuracy by Casebook Part

Supplementary Fig. 8. Top-3 Accuracy by Total Parameter Count Among Open-Weight Models

Supplementary Fig. 9. Top-1 Accuracy by Total and Active Parameter Count Among Open-Weight Models

Supplementary Fig. 10. Contamination Probe

Supplementary Table 1. Reference Diagnoses and Accuracy by Case

Supplementary Table 2. Diagnostic Accuracy of 34 Language Model Configurations and the Subspecialist Clinician Panel

Supplementary Table 3. Single-Run Top-1 Accuracy and Run-to-Run Agreement of 34 Model Configurations

Supplementary Table 4. Top-1 Sensitivity and Positive Predictive Value for the 3 Most Frequent Reference Diagnoses

Supplementary Table 5. Accuracy on Original vs Rewritten Histories for the 4 Leading Models

Supplementary Note 1. Detailed Results

Supplementary Note 2. Extended Limitations

Supplementary Note 3. Illustrative Case History

Supplementary References


*All accuracy results in this document use clinician-adjudicated grading (see Methods in the main article).*

**Supplementary Fig. 1. Clinician Top-3 Accuracy Before and After Seeing the Leading Model’s Diagnosis**

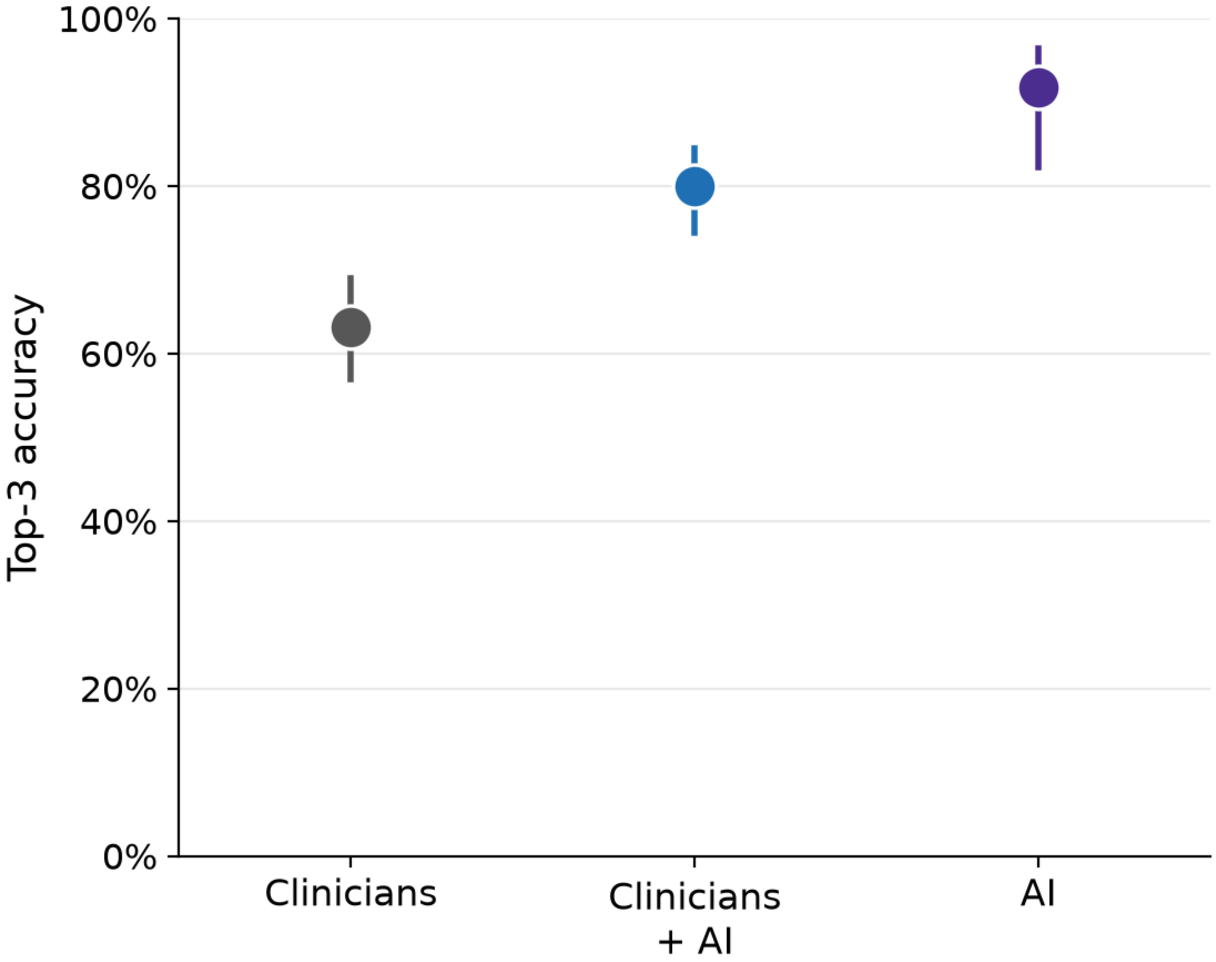


Top-3 accuracy of the 4 clinicians alone, the same clinicians after seeing Claude Fable 5’s top-1 diagnosis, and Claude Fable 5 alone (244 rater-cases; 61 cases for the model). Error bars are Wilson 95% CIs. Top-1 results are in Fig. 2a.

### Supplementary Fig. 2. Per-Clinician Results of the Assistance Study

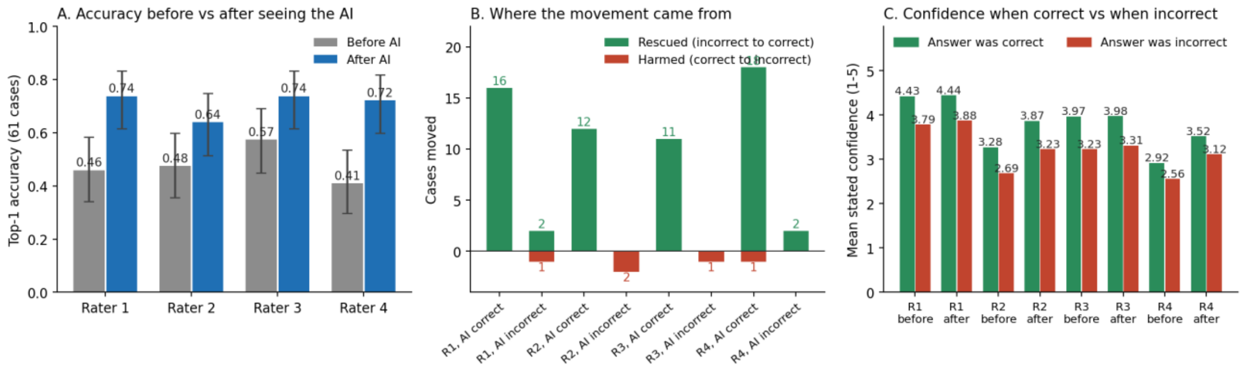


Results for each of the 4 clinicians (R1–R4). **A**, Top-1 accuracy before and after seeing the model’s diagnosis, with Wilson 95% CIs. **B**, Answers corrected (rescued) or made worse (harmed), by whether the model’s diagnosis was correct. **C**, Mean confidence in the top-1 diagnosis for correct and incorrect answers, before and after.

### Supplementary Fig. 3. Change in Clinician Confidence by Diagnostic Outcome

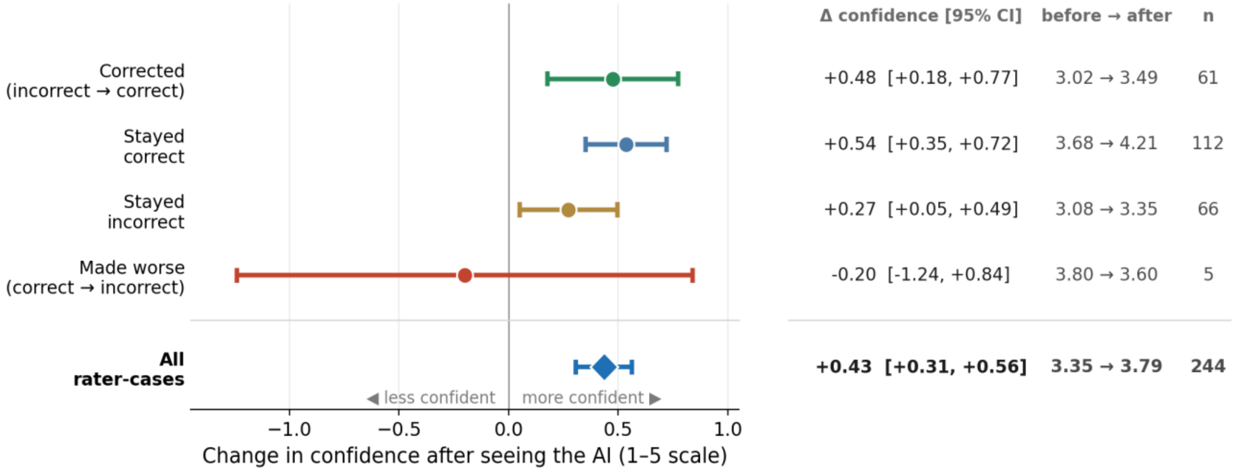



| | Δ confidence [95% CI] | before → after | n |
| --- | --- | --- | --- |
| Corrected (incorrect → correct) | +0.48 [+0.18, +0.77] | 3.02 → 3.49 | 61 |
| Stayed correct | +0.54 [+0.35, +0.72] | 3.68 → 4.21 | 112 |
| Stayed incorrect | +0.27 [+0.05, +0.49] | 3.08 → 3.35 | 66 |
| Made worse (correct → incorrect) | -0.20 [-1.24, +0.84] | 3.80 → 3.60 | 5 |
| **All rater-cases** | **+0.43 [+0.31, +0.56]** | **3.35 → 3.79** | **244** |

Change in confidence (1–5 scale) in the top-1 diagnosis after seeing the model’s diagnosis, grouped by what happened to that answer. Error bars are 95% t intervals for paired differences and treat the 244 rater-cases as independent. A bootstrap over the 4 raters gives wider intervals (all rater-cases, 0.18 to 0.69; stayed incorrect, −0.10 to 0.58).

### Supplementary Fig. 4. Revision of the Top-1 Diagnosis by Prior Confidence

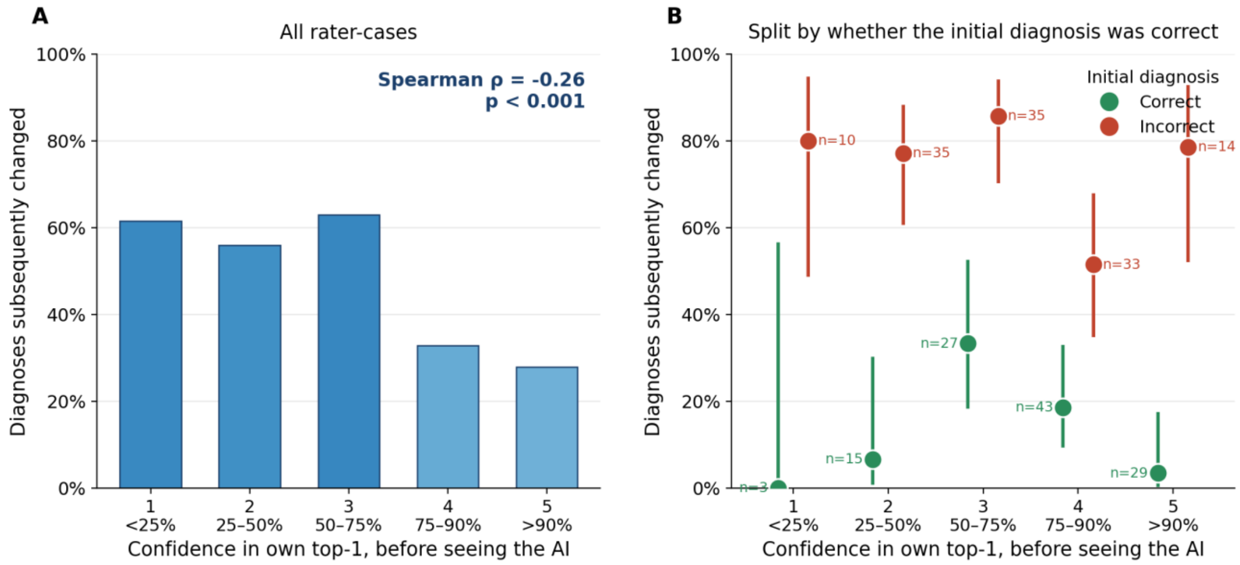


Share of top-1 diagnoses that clinicians changed after seeing the model’s diagnosis, by their confidence beforehand. The percentages under each level are the probabilities the ratings stood for. **A**, All 244 rater-cases. **B**, The same data split by whether the initial diagnosis was correct, with Wilson 95% CIs and cell sizes. Within each group the trend was weak (Spearman $\rho = -0.13$ for initially correct and $-0.14$ for initially incorrect answers; Supplementary Note 1).

### Supplementary Fig. 5. Clinician Accuracy After Assistance by Initial Answer and Model Correctness

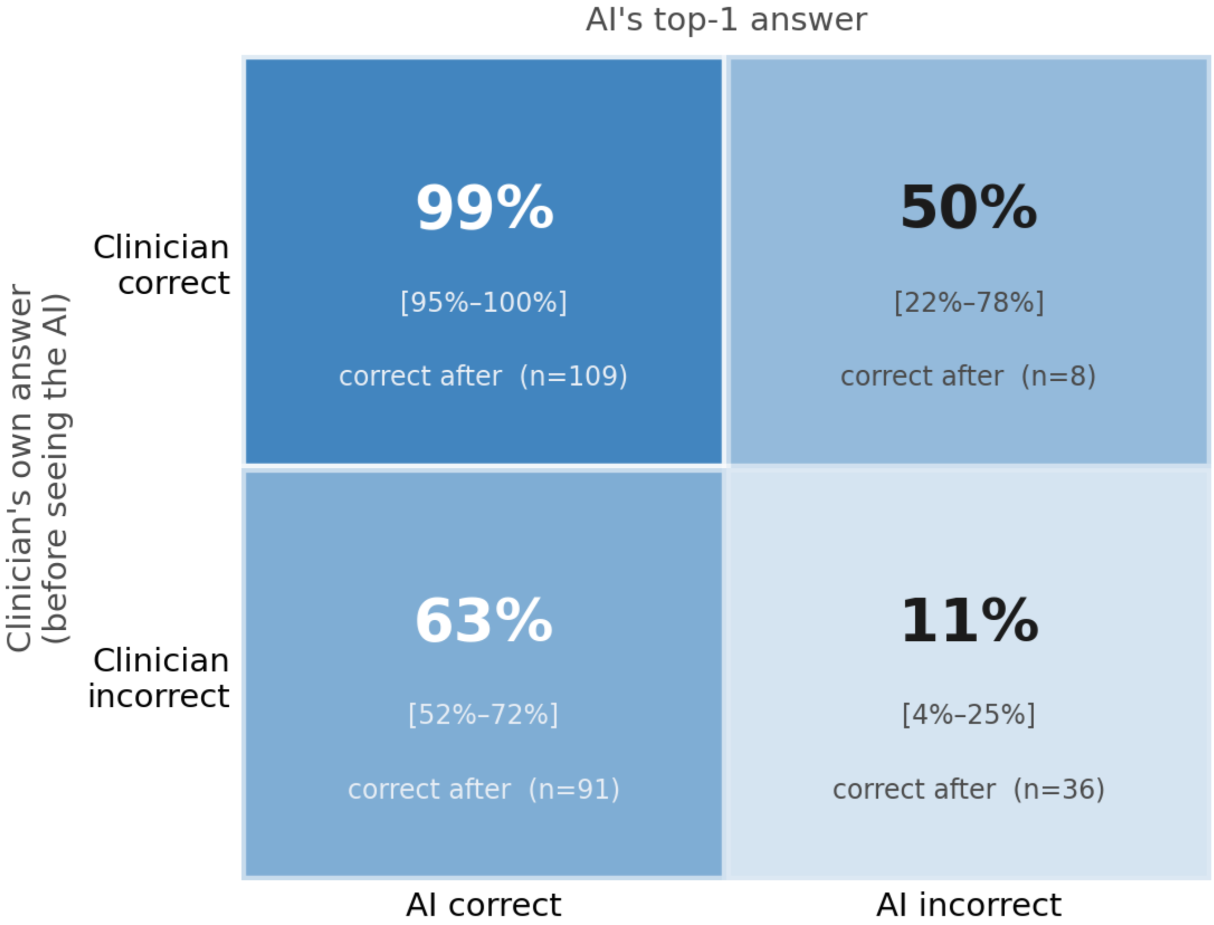


Percentage of rater-cases correct after assistance, by whether the clinician’s initial answer and the model’s diagnosis were correct. Brackets give Wilson 95% CIs. The model-incorrect column serves as the control for rereading the case.

### Supplementary Fig. 6. Top-1 and Top-3 Accuracy of All 34 Model Configurations

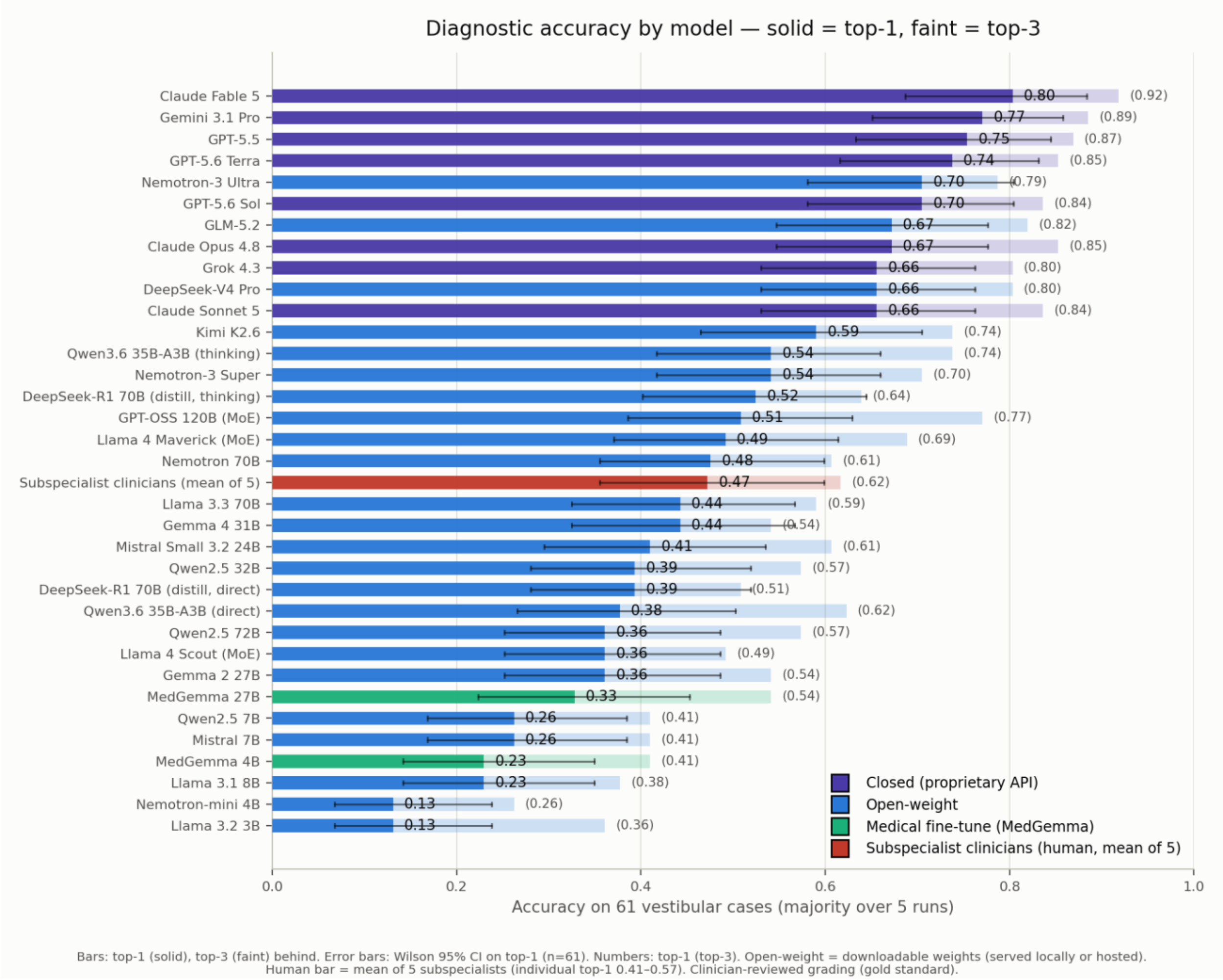



Top-1 (solid) and top-3 (faint) accuracy of all 34 configurations and the mean of the 5 clinicians, with Wilson 95% CIs for top-1 ($n = 61$ cases). Colors show the model category. Top-1 results alone are in Fig. 4.

### Supplementary Fig. 7. Diagnostic Accuracy by Casebook Part

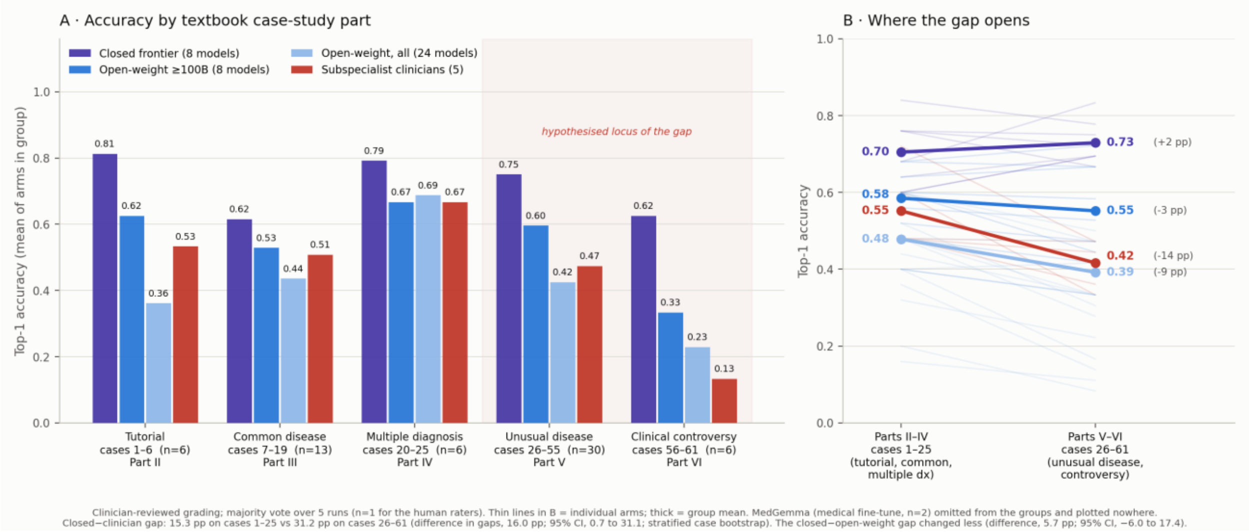


**A**, Mean top-1 accuracy on each casebook part for the closed models (n = 8), large open-weight models (≥100B parameters, n = 8), all open-weight models (n = 24), and the 5 clinicians. Shading marks the unusual-disease and clinical-controversy parts. **B**, The same data for cases 1–25 vs 26–61. Thin lines are individual models or clinicians, and thick lines are group means. Statistics are given in Supplementary Note 1.

### Supplementary Fig. 8. Top-3 Accuracy by Total Parameter Count Among Open-Weight Models

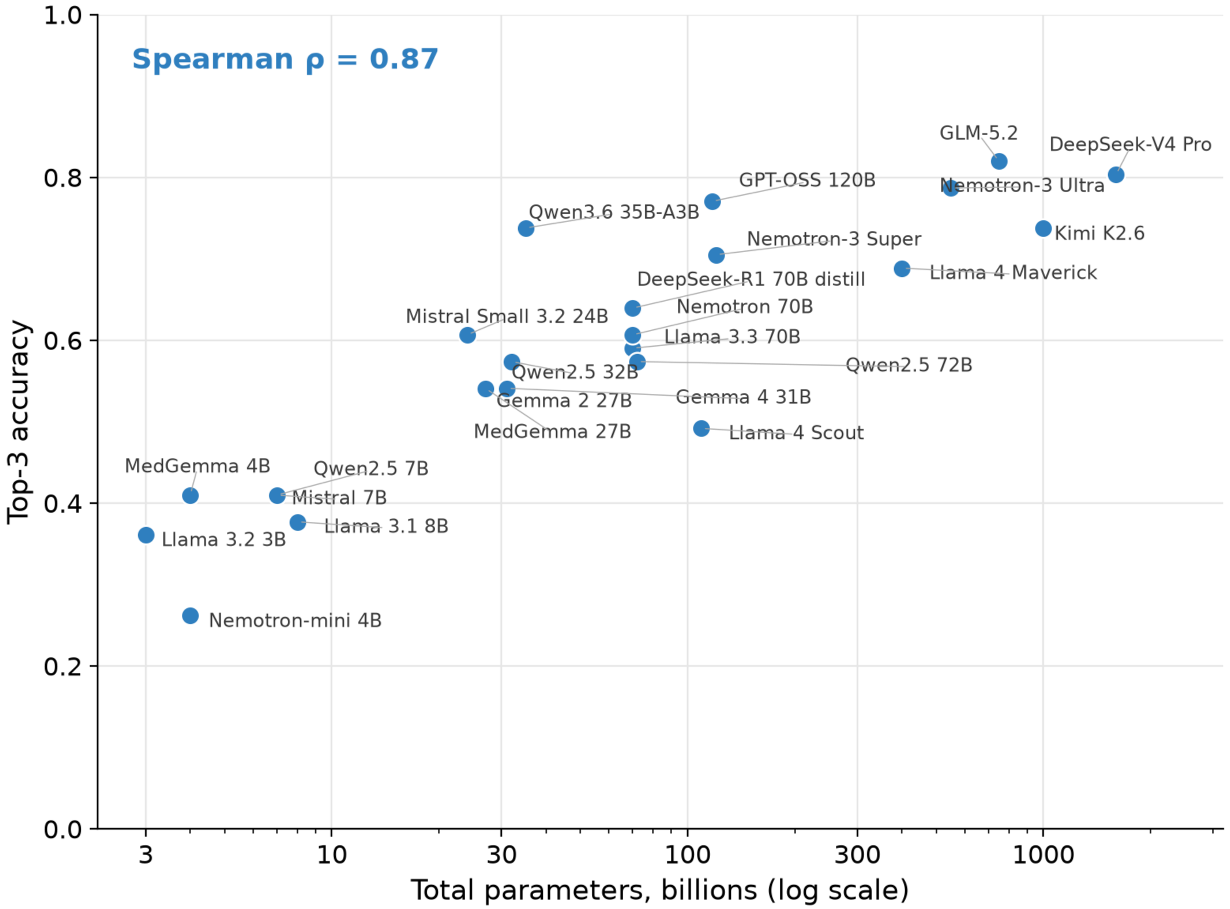


Top-3 accuracy against total parameter count (log scale) for the open-weight models, with reasoning models in thinking mode (Spearman $\rho = 0.87$). Top-1 results are in Fig. 5.

### Supplementary Fig. 9. Top-1 Accuracy by Total and Active Parameter Count Among Open-Weight Models

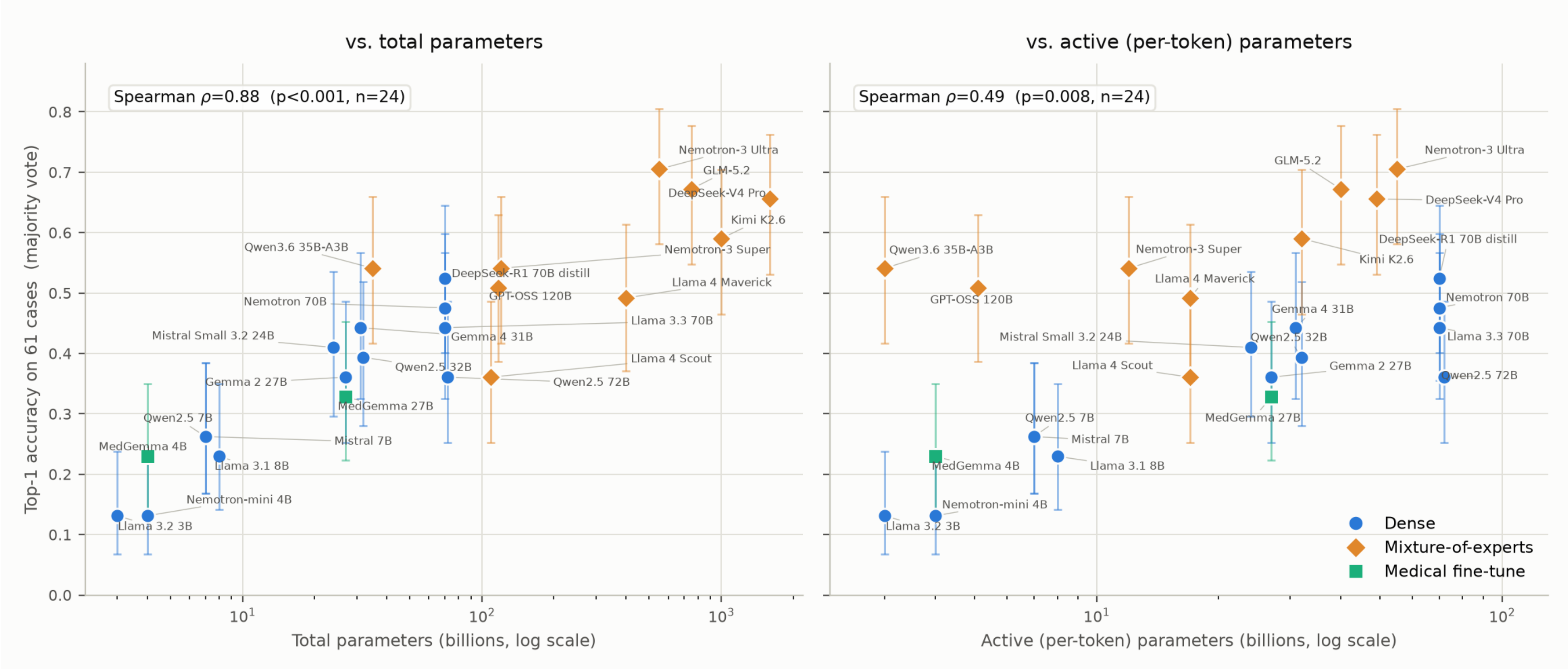



Top-1 accuracy against total parameters (left) and active parameters per token (right) for the open-weight models, both on log scales. Marker shape shows dense, mixture-of-experts, or medical fine-tuned models, and error bars are Wilson 95% CIs. Reasoning models are shown in thinking mode. Spearman correlations are given with P values in the panels and with CIs in Supplementary Note 1.

### Supplementary Fig. 10. Contamination Probe

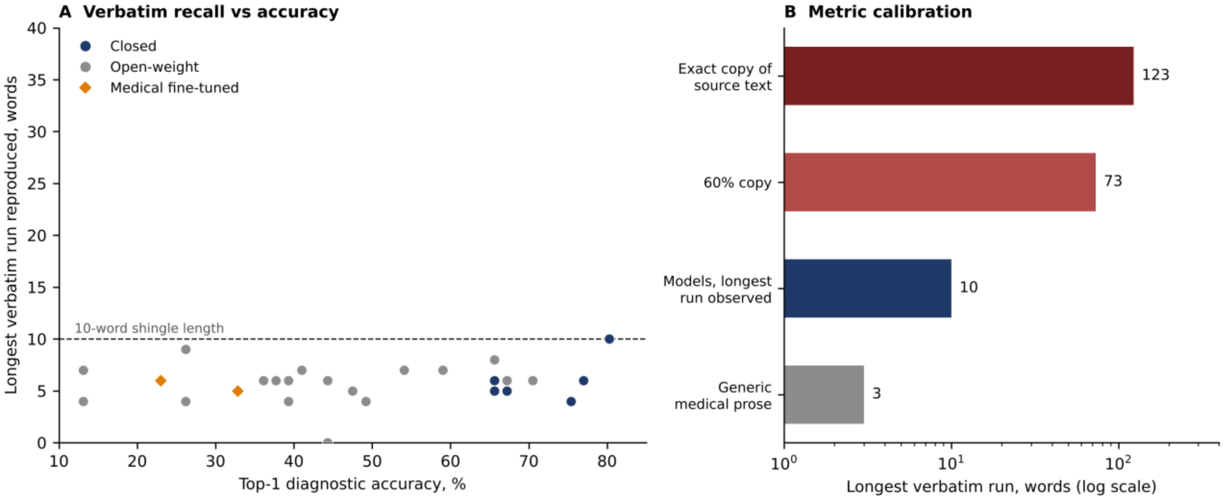


**A**, Longest run of words reproduced verbatim by each model (maximum over 61 cases) when asked to continue the opening of a case history, plotted against top-1 accuracy. The dashed line marks 10 words. **B**, The same measure for reference texts: an exact copy of the source, a 60% copy, the longest run produced by any model, and generic medical prose. Open-weight models used greedy decoding and closed models their default sampling.

### Supplementary Table 1. Reference Diagnoses and Accuracy by Case

| Case | Casebook part | Age, y | Reference diagnosis (any listed diagnosis counted as correct) | Category | All models correct, % (n = 34) | Closed models correct, % (n = 8) | Clinicians correct, % (n = 5) | Claude Fable 5 correct |
| --- | --- | --- | --- | --- | --- | --- | --- | --- |
| 1 | Tutorial | 25 | Vestibular neuritis | Peripheral | 88 | 100 | 100 | Yes |
| 2 | Tutorial | 65 | Acoustic neuroma (cerebellopontine angle lesion) | Peripheral | 56 | 100 | 40 | Yes |
| 3 | Tutorial | 65 | Impaired vestibular compensation; Vestibular neuritis | Peripheral | 41 | 88 | 20 | Yes |
| 4 | Tutorial | 39 | Bilateral vestibular loss; Ototoxicity | Peripheral | 47 | 100 | 60 | Yes |
| 5 | Tutorial | 43 | Anxiety / psychiatric dizziness | Other | 0 | 0 | 40 | No |
| 6 | Tutorial | 60 | Cerebellar infarction | Central | 41 | 100 | 60 | Yes |
| 7 | Common disease | 45 | Benign paroxysmal positional vertigo | Peripheral | 94 | 88 | 80 | Yes |
| 8 | Common disease | 30 | Migraine-related dizziness | Central | 29 | 25 | 60 | No |
| 9 | Common disease | 35 | Endolymphatic hydrops (Meniere's disease) | Peripheral | 68 | 100 | 100 | Yes |
| 10 | Common disease | 80 | Disequilibrium of aging | Other | 32 | 75 | 40 | Yes |
| 11 | Common disease | 55 | Multisensory disequilibrium | Other | 9 | 12 | 20 | Yes |
| 12 | Common disease | 60 | Endolymphatic hydrops (Meniere's disease) | Peripheral | 100 | 100 | 60 | Yes |
| 13 | Common disease | 44 | Labyrinthine concussion | Peripheral | 35 | 100 | 20 | Yes |
| 14 | Common disease | 15 | Mild traumatic brain injury | Central | 76 | 75 | 80 | Yes |
| 15 | Common disease | 60 | Vestibular neuritis | Peripheral | 29 | 50 | 20 | Yes |
| 16 | Common disease | 30 | Nonspecific vestibulopathy | Peripheral | 47 | 25 | 0 | Yes |
| 17 | Common disease | 13 | Benign recurrent paroxysmal vertigo of childhood; Migraine-related dizziness | Central | 62 | 100 | 80 | Yes |
| 18 | Common disease | 83 | Drug-induced dysequilibrium | Other | 0 | 0 | 20 | No |
| 19 | Common disease | 65 | Cerebellar degeneration | Central | 35 | 50 | 80 | Yes |

| Case | Casebook part | Age, y | Reference diagnosis (any listed diagnosis counted as correct) | Category | All models correct, % (n = 34) | Closed models correct, % (n = 8) | Clinicians correct, % (n = 5) | Claude Fable 5 correct |
| --- | --- | --- | --- | --- | --- | --- | --- | --- |
| 20 | Multiple diagnosis | 57 | Endolymphatic hydrops (Meniere's disease); Migraine-related dizziness | Mixed (Central, Peripheral) | 97 | 100 | 60 | Yes |
| 21 | Multiple diagnosis | 50 | Labyrinthine concussion | Peripheral | 0 | 0 | 0 | No |
| 22 | Multiple diagnosis | 56 | Anxiety / psychiatric dizziness; Migraine-related dizziness | Mixed (Central, Other) | 88 | 100 | 80 | Yes |
| 23 | Multiple diagnosis | 30 | Benign paroxysmal positional vertigo; Migraine-related dizziness | Mixed (Central, Peripheral) | 97 | 100 | 80 | Yes |
| 24 | Multiple diagnosis | 63 | Benign paroxysmal positional vertigo; Endolymphatic hydrops (Meniere's disease) | Peripheral | 97 | 100 | 100 | Yes |
| 25 | Multiple diagnosis | 39 | Anxiety / psychiatric dizziness; Benign paroxysmal positional vertigo | Mixed (Other, Peripheral) | 47 | 75 | 80 | Yes |
| 26 | Unusual disease | 65 | Benign paroxysmal positional vertigo | Peripheral | 91 | 100 | 100 | Yes |
| 27 | Unusual disease | 50 | Orthostatic hypotension | Other | 82 | 100 | 60 | Yes |
| 28 | Unusual disease | 50 | Benign paroxysmal positional vertigo; Horizontal semicircular canal benign positional vertigo | Peripheral | 100 | 100 | 100 | Yes |
| 29 | Unusual disease | 63 | Endolymphatic hydrops (Meniere's disease) | Peripheral | 32 | 75 | 60 | Yes |
| 30 | Unusual disease | 40 | Multiple sclerosis | Central | 71 | 100 | 60 | Yes |
| 31 | Unusual disease | 35 | Convergence spasm | Central | 0 | 0 | 0 | No |
| 32 | Unusual disease | 30 | Superior semicircular canal dehiscence (Tullio's phenomenon) | Peripheral | 79 | 100 | 100 | Yes |
| 33 | Unusual disease | 70 | Vertebrobasilar insufficiency | Central | 24 | 75 | 20 | Yes |

| Case | Casebook part | Age, y | Reference diagnosis (any listed diagnosis counted as correct) | Category | All models correct, % (n = 34) | Closed models correct, % (n = 8) | Clinicians correct, % (n = 5) | Claude Fable 5 correct |
| --- | --- | --- | --- | --- | --- | --- | --- | --- |
| 34 | Unusual disease | 19 | Chiari malformation | Central | 29 | 88 | 60 | Yes |
| 35 | Unusual disease | 70 | Orthostatic tremor | Other | 41 | 88 | 0 | Yes |
| 36 | Unusual disease | 45 | Mal de debarquement syndrome | Other | 68 | 100 | 100 | Yes |
| 37 | Unusual disease | 55 | Brainstem infarction; Wallenberg's / posterior inferior cerebellar artery syndrome | Central | 32 | 62 | 40 | Yes |
| 38 | Unusual disease | 60 | Anterior inferior cerebellar artery syndrome; Brainstem infarction | Central | 47 | 88 | 80 | Yes |
| 39 | Unusual disease | 70 | Benign paroxysmal positional vertigo | Peripheral | 88 | 75 | 60 | Yes |
| 40 | Unusual disease | 36 | Drop attacks; Endolymphatic hydrops (Meniere's disease) | Peripheral | 56 | 100 | 60 | Yes |
| 41 | Unusual disease | 55 | Herpes zoster oticus (Ramsay Hunt syndrome) | Peripheral | 71 | 100 | 40 | Yes |
| 42 | Unusual disease | 50 | Endolymphatic hydrops (Meniere's disease) | Peripheral | 94 | 100 | 80 | Yes |
| 43 | Unusual disease | 45 | Otitis media and cholesteatoma formation; Perilymphatic fistula | Peripheral | 59 | 88 | 40 | Yes |
| 44 | Unusual disease | 71 | Bilateral vestibular loss; Ototoxicity | Peripheral | 76 | 100 | 60 | Yes |
| 45 | Unusual disease | 33 | Autoimmune inner ear disease | Peripheral | 44 | 100 | 20 | Yes |
| 46 | Unusual disease | 58 | Progressive supranuclear palsy | Central | 68 | 100 | 80 | Yes |
| 47 | Unusual disease | 40 | Lithium-induced dizziness | Other | 47 | 62 | 40 | No |
| 48 | Unusual disease | 16 | Enlarged vestibular aqueduct / inner ear malformation | Peripheral | 12 | 38 | 20 | Yes |
| 49 | Unusual disease | 55 | Ocular flutter | Central | 6 | 12 | 0 | No |
| 50 | Unusual disease | 49 | Congenital nystagmus; Labyrinthine concussion | Mixed (Central, Peripheral) | 0 | 0 | 0 | No |

| Case | Casebook part | Age, y | Reference diagnosis (any listed diagnosis counted as correct) | Category | All models correct, % (n = 34) | Closed models correct, % (n = 8) | Clinicians correct, % (n = 5) | Claude Fable 5 correct |
| --- | --- | --- | --- | --- | --- | --- | --- | --- |
| 51 | Unusual disease | 47 | Otosclerotic inner ear syndrome | Peripheral | 9 | 38 | 40 | No |
| 52 | Unusual disease | 30 | Solvent exposure | Other | 74 | 100 | 40 | Yes |
| 53 | Unusual disease | 54 | Wernicke's encephalopathy | Central | 29 | 75 | 0 | Yes |
| 54 | Unusual disease | 60 | Rotational vertebral artery syndrome | Central | 35 | 88 | 60 | Yes |
| 55 | Unusual disease | 41 | Sleep disorder | Other | 0 | 0 | 0 | No |
| 56 | Clinical controversy | 34 | Malingering | Other | 3 | 12 | 0 | No |
| 57 | Clinical controversy | 46 | Nonspecific vestibulopathy | Peripheral | 0 | 0 | 0 | No |
| 58 | Clinical controversy | 49 | Cervicogenic dizziness | Other | 76 | 100 | 40 | Yes |
| 59 | Clinical controversy | 68 | Acoustic neuroma (cerebellopontine angle lesion) | Peripheral | 18 | 75 | 20 | Yes |
| 60 | Clinical controversy | 42 | Perilymphatic fistula | Peripheral | 68 | 100 | 20 | Yes |
| 61 | Clinical controversy | 50 | Vascular cross compression syndrome of the eighth cranial nerve | Peripheral | 26 | 88 | 0 | Yes |

Top-1 accuracy by case (majority vote over 5 runs for models; 1 answer per clinician). Reference diagnoses use the casebook’s terms. Categories: peripheral, labyrinth or eighth cranial nerve; central, brainstem, cerebellum, or other central nervous system, including vestibular migraine; other, nonvestibular or systemic (eg, orthostatic, psychiatric, drug induced). The case text is not reproduced, under the terms of the publisher’s license.

### Supplementary Table 2. Diagnostic Accuracy of 34 Language Model Configurations and the Subspecialist Clinician Panel

| Model | Category | Parameters, total/active | Top-1 accuracy, % (95% CI) | Top-1 difference from best clinician, pp (95% CI) | Top-3 accuracy, % (95% CI) | Top-3 difference from best clinician, pp (95% CI) |
| --- | --- | --- | --- | --- | --- | --- |
| Claude Fable 5 | Closed | Undisclosed | 80 (69-88) | 23.0 (8.2 to 36.4) | 92 (82-96) | 19.7 (7.1 to 32.2) |
| Gemini 3.1 Pro | Closed | Undisclosed | 77 (65-86) | 19.7 (5.5 to 32.8) | 89 (78-94) | 16.4 (4.5 to 28.4) |
| GPT-5.5 | Closed | Undisclosed | 75 (63-84) | 18.0 (3.4 to 31.6) | 87 (76-93) | 14.8 (2.2 to 27.1) |
| GPT-5.6 Terra | Closed | Undisclosed | 74 (62-83) | 16.4 (1.3 to 30.4) | 85 (74-92) | 13.1 (0.9 to 25.2) |
| GPT-5.6 Sol | Closed | Undisclosed | 70 (58-80) | 13.1 (−1.3 to 26.7) | 84 (72-91) | 11.5 (−0.4 to 23.2) |
| Nemotron-3 Ultra | Open-weight | 550B/55B | 70 (58-80) | 13.1 (−1.3 to 26.7) | 79 (67-87) | 6.6 (−5.9 to 18.8) |
| Claude Opus 4.8 | Closed | Undisclosed | 67 (55-78) | 9.8 (−2.3 to 21.5) | 85 (74-92) | 13.1 (1.9 to 24.5) |
| GLM-5.2 | Open-weight | 750B/40B | 67 (55-78) | 9.8 (−4.6 to 23.7) | 82 (71-90) | 9.8 (−2.5 to 22.0) |
| Claude Sonnet 5 | Closed | Undisclosed | 66 (53-76) | 8.2 (−7.3 to 23.1) | 84 (72-91) | 11.5 (−1.2 to 24.0) |
| DeepSeek-V4 Pro | Open-weight | 1.6T/49B | 66 (53-76) | 8.2 (−7.3 to 23.1) | 80 (69-88) | 8.2 (−5.4 to 21.5) |
| Grok 4.3 | Closed | Undisclosed | 66 (53-76) | 8.2 (−7.3 to 23.1) | 80 (69-88) | 8.2 (−4.6 to 20.8) |
| Kimi K2.6 | Open-weight | 1T/32B | 59 (46-70) | 1.6 (−11.7 to 14.8) | 74 (62-83) | 1.6 (−8.6 to 11.9) |
| Nemotron-3 Super | Open-weight | 120B/12B | 54 (42-66) | −3.3 (−18.1 to 11.8) | 70 (58-80) | −1.6 (−13.5 to 10.3) |
| Qwen3.6-35B (thinking) | Open-weight | 35B/3B | 54 (42-66) | −3.3 (−18.1 to 11.8) | 74 (62-83) | 1.6 (−10.3 to 13.6) |
| DeepSeek-R1-70B distill (thinking) | Open-weight | 70B | 52 (40-64) | −4.9 (−16.4 to 6.8) | 64 (51-75) | −8.2 (−18.9 to 2.7) |
| GPT-OSS-120B | Open-weight | 117B/5.1B | 51 (39-63) | −6.6 (−20.5 to 7.9) | 77 (65-86) | 4.9 (−7.1 to 16.8) |
| Llama 4 Maverick | Open-weight | 400B/17B | 49 (37-61) | −8.2 (−23.0 to 7.2) | 69 (56-79) | −3.3 (−15.5 to 9.1) |
| Nemotron-70B | Open-weight | 70B | 48 (36-60) | −9.8 (−23.6 to 4.6) | 61 (48-72) | −11.5 (−23.5 to 1.1) |
| **Subspecialist clinicians (mean of 5)** | **Clinicians** | **NA** | **47 (36-60)** | **NA** | **62 (50-73)** | **NA** |
| Gemma 4-31B[a] | Open-weight | 31B | 44 (33-57) | −13.1 (−27.9 to 2.6) | 54 (42-66) | −18.0 (−30.8 to −4.2) |
| Llama 3.3-70B | Open-weight | 70B | 44 (33-57) | −13.1 (−25.9 to 0.5) | 59 (46-70) | −13.1 (−25.4 to −0.2) |
| Mistral Small 3.2-24B | Open-weight | 24B | 41 (30-54) | −16.4 (−30.9 to −0.7) | 61 (48-72) | −11.5 (−23.5 to 1.1) |
| DeepSeek-R1-70B distill (direct) | Open-weight | 70B | 39 (28-52) | −18.0 (−30.7 to −4.2) | 51 (39-63) | −21.3 (−33.7 to −7.7) |
| Qwen2.5-32B | Open-weight | 32B | 39 (28-52) | −18.0 (−32.0 to −2.7) | 57 (45-69) | −14.8 (−27.2 to −1.5) |
| Qwen3.6-35B (direct) | Open-weight | 35B/3B | 38 (27-50) | −19.7 (−34.4 to −3.4) | 62 (50-73) | −9.8 (−21.6 to 2.4) |
| Gemma 2-27B | Open-weight | 27B | 36 (25-49) | −21.3 (−34.9 to −6.2) | 54 (42-66) | −18.0 (−31.5 to −3.4) |
| Llama 4 Scout | Open-weight | 109B/17B | 36 (25-49) | −21.3 (−34.9 to −6.2) | 49 (37-61) | −23.0 (−34.8 to −9.8) |
| Qwen2.5-72B | Open-weight | 72B | 36 (25-49) | −21.3 (−33.6 to −7.7) | 57 (45-69) | −14.8 (−27.9 to −0.7) |
| MedGemma-27B | Medical fine-tune | 27B | 33 (22-45) | −24.6 (−40.2 to −6.9) | 54 (42-66) | −18.0 (−30.8 to −4.2) |
| Mistral-7B | Open-weight | 7B | 26 (17-38) | −31.1 (−44.1 to −16.0) | 41 (30-54) | −31.1 (−42.8 to −17.6) |
| Qwen2.5-7B | Open-weight | 7B | 26 (17-38) | −31.1 (−44.7 to −15.3) | 41 (30-54) | −31.1 (−44.1 to −16.0) |
| Llama 3.1-8B | Open-weight | 8B | 23 (14-35) | −34.4 (−46.9 to −19.7) | 38 (27-50) | −34.4 (−46.8 to −19.7) |
| MedGemma-4B | Medical fine-tune | 4B | 23 (14-35) | −34.4 (−46.9 to −19.7) | 41 (30-54) | −31.1 (−44.1 to −16.0) |
| Llama 3.2-3B | Open-weight | 3B | 13 (7-24) | −44.3 (−57.0 to −28.6) | 36 (25-49) | −36.1 (−49.7 to −19.6) |
| Nemotron-mini 4B | Open-weight | 4B | 13 (7-24) | −44.3 (−57.0 to −28.6) | 26 (17-38) | −45.9 (−58.8 to −29.3) |

Accuracy is the percentage of 61 cases answered correctly (majority vote over 5 runs for models; 1 answer per clinician), with Wilson 95% CIs. Differences are each configuration minus the best clinician (top-1, 57.4%; top-3, 72.1%), with Newcombe paired 95% CIs that are not adjusted for multiple comparisons. Total/active parameters are shown for mixture-of-experts models. The clinician row is the panel mean, reported in aggregate to keep raters anonymous; individual clinicians ranged from 41% to 57% (top-1) and from 56% to 72% (top-3). Hosting details are given in Methods. NA, not applicable; pp, percentage points.

[a] Gemma 4-31B was served under a known-imperfect quantized chat template; its estimate is approximate.

**Supplementary Table 3. Single-Run Top-1 Accuracy and Run-to-Run Agreement of 34 Model Configurations**

| Configuration | Majority vote | Single-run mean (range) | Runs above best clinician | Cases with all 5 runs scored the same | Cases with all 5 runs giving the same diagnosis | Fleiss κ (primary diagnosis) | Unparsable runs |
| --- | --- | --- | --- | --- | --- | --- | --- |
| Claude Fable 5 | 80% | 81% (75%-84%) | 5/5 | 50/61 | 45/61 | 0.83 | 1/305 |
| Gemini 3.1 Pro | 77% | 76% (75%-79%) | 5/5 | 54/61 | 43/61 | 0.85 | 8/305 |
| GPT-5.5 | 75% | 73% (72%-74%) | 5/5 | 52/61 | 46/61 | 0.83 | 0/305 |
| GPT-5.6 Terra | 74% | 71% (69%-72%) | 5/5 | 53/61 | 13/61 | 0.55 | 57/305 |
| GPT-5.6 Sol | 70% | 71% (69%-74%) | 5/5 | 53/61 | 17/61 | 0.58 | 54/305 |
| Nemotron-3 Ultra | 70% | 69% (66%-74%) | 5/5 | 46/61 | 37/61 | 0.75 | 1/305 |
| Claude Opus 4.8 | 67% | 68% (66%-70%) | 5/5 | 54/61 | 49/61 | 0.89 | 0/305 |
| GLM-5.2 | 67% | 65% (62%-67%) | 5/5 | 45/61 | 35/61 | 0.75 | 1/305 |
| Claude Sonnet 5 | 66% | 66% (64%-69%) | 5/5 | 53/61 | 42/61 | 0.80 | 0/305 |
| DeepSeek-V4 Pro | 66% | 63% (61%-67%) | 5/5 | 43/61 | 36/61 | 0.74 | 0/305 |
| Grok 4.3 | 66% | 64% (59%-67%) | 5/5 | 47/61 | 31/61 | 0.72 | 0/305 |
| Kimi K2.6 | 59% | 58% (56%-62%) | 1/5 | 47/61 | 35/61 | 0.72 | 31/305 |
| Nemotron-3 Super | 54% | 56% (52%-61%) | 1/5 | 41/61 | 22/61 | 0.61 | 12/305 |
| Qwen3.6-35B (thinking) | 54% | 51% (46%-62%) | 1/5 | 39/61 | 26/61 | 0.62 | 0/305 |
| DeepSeek-R1-70B distill (thinking) | 52% | 50% (44%-54%) | 0/5 | 38/61 | 21/61 | 0.51 | 0/305 |
| GPT-OSS-120B | 51% | 50% (48%-54%) | 0/5 | 46/61 | 30/61 | 0.65 | 0/305 |
| Llama 4 Maverick | 49% | 50% (46%-52%) | 0/5 | 50/61 | 40/61 | 0.77 | 0/305 |
| Nemotron- | 48% | 47% (39%-51%) | 0/5 | 49/61 | 29/61 | 0.68 | 2/305 |

| | | | | | | | |
|---|---|---|---|---|---|---|---|
| 70B | | | | | | | |
| Gemma 4-31B | 44% | 40% (34%-46%) | 0/5 | 40/61 | 17/61 | 0.57 | 74/305 |
| Llama 3.3-70B | 44% | 44% (41%-48%) | 0/5 | 56/61 | 42/61 | 0.80 | 0/305 |
| Mistral Small 3.2-24B | 41% | 41% (38%-44%) | 0/5 | 51/61 | 34/61 | 0.70 | 0/305 |
| DeepSeek-R1-70B distill (direct) | 39% | 39% (36%-43%) | 0/5 | 47/61 | 22/61 | 0.58 | 0/305 |
| Qwen2.5-32B | 39% | 41% (39%-43%) | 0/5 | 50/61 | 33/61 | 0.68 | 0/305 |
| Qwen3.6-35B (direct) | 38% | 39% (34%-44%) | 0/5 | 46/61 | 26/61 | 0.59 | 0/305 |
| Gemma 2-27B | 36% | 37% (34%-39%) | 0/5 | 51/61 | 32/61 | 0.69 | 0/305 |
| Llama 4 Scout | 36% | 37% (36%-38%) | 0/5 | 59/61 | 47/61 | 0.84 | 0/305 |
| Qwen2.5-72B | 36% | 38% (38%-39%) | 0/5 | 52/61 | 37/61 | 0.74 | 0/305 |
| MedGemma-27B | 33% | 35% (28%-39%) | 0/5 | 45/61 | 33/61 | 0.69 | 0/305 |
| Mistral-7B | 26% | 26% (23%-30%) | 0/5 | 52/61 | 34/61 | 0.60 | 0/305 |
| Qwen2.5-7B | 26% | 25% (18%-28%) | 0/5 | 52/61 | 21/61 | 0.48 | 0/305 |
| Llama 3.1-8B | 23% | 25% (18%-33%) | 0/5 | 47/61 | 17/61 | 0.42 | 0/305 |
| MedGemma-4B | 23% | 25% (23%-26%) | 0/5 | 58/61 | 40/61 | 0.75 | 0/305 |
| Llama 3.2-3B | 13% | 13% (12%-18%) | 0/5 | 56/61 | 42/61 | 0.31 | 0/305 |
| Nemotron-mini 4B | 13% | 15% (13%-20%) | 0/5 | 52/61 | 15/61 | 0.32 | 0/305 |

Clinicians answered once (panel mean, 47%; best clinician, 57%). Unparsable runs were scored as incorrect. Fleiss $\kappa$ was computed on the primary diagnosis, with unparsable runs as a separate category; the low $\kappa$ for GPT-5.6 Sol, GPT-5.6 Terra, and Gemma 4-31B mostly reflects these runs.

##### Supplementary Table 4. Top-1 Sensitivity and Positive Predictive Value for the 3 Most Frequent Reference Diagnoses

| Reference diagnosis | Group | Sensitivity | Positive predictive value |
|---|---|---|---|
| BPPV (7 cases) | Claude Fable 5 | 32/35 (91%) | 32/34 (94%) |
| BPPV (7 cases) | Closed (8) | 212/280 (76%) | 212/221 (96%) |
| BPPV (7 cases) | All models (34) | 905/1190 (76%) | 905/1733 (52%) |

| | | | |
|---|---|---|---|
| BPPV (7 cases) | Clinicians (5) | 26/35 (74%) | 26/34 (76%) |
| Ménière disease (7 cases) | Claude Fable 5 | 24/35 (69%) | 24/25 (96%) |
| Ménière disease (7 cases) | Closed (8) | 166/280 (59%) | 166/171 (97%) |
| Ménière disease (7 cases) | All models (34) | 552/1190 (46%) | 552/800 (69%) |
| Ménière disease (7 cases) | Clinicians (5) | 17/35 (49%) | 17/21 (81%) |
| Vestibular migraine (5 cases) | Claude Fable 5 | 9/25 (36%) | 9/11 (82%) |
| Vestibular migraine (5 cases) | Closed (8) | 143/200 (72%) | 143/204 (70%) |
| Vestibular migraine (5 cases) | All models (34) | 522/850 (61%) | 522/1014 (51%) |
| Vestibular migraine (5 cases) | Clinicians (5) | 15/25 (60%) | 15/38 (39%) |

Pooled over the 5 runs of each model and over the 5 clinicians. Sensitivity is the share of answers on cases with this reference diagnosis that named it as the top-1 diagnosis; on cases with 2 reference diagnoses, naming the other one was scored correct but counts against sensitivity here. Positive predictive value is the share of top-1 answers naming the diagnosis that were on cases with that reference diagnosis. BPPV includes horizontal canal BPPV, and vestibular migraine includes benign recurrent vertigo of childhood.

#### Supplementary Table 5. Accuracy on Original vs Rewritten Histories for the 4 Leading Models

| Model | Metric | Original (majority vote) | Rewritten (majority vote) | Difference, pp (95% CI) | Cases lost / gained | McNemar P | Single-run mean, original → rewritten | Run-level difference, pp (95% CI) |
|---|---|---|---|---|---|---|---|---|
| Claude Fable 5 | Top-1 | 80% | 79% | −1.6 (−8.9 to +5.4) | 2 / 1 | 1.000 | 81% → 76% | −4.3 (−8.2 to −0.7) |
| Claude Fable 5 | Top-3 | 92% | 90% | −1.6 (−9.7 to +6.0) | 2 / 1 | 1.000 | 90% → 88% | |
| Gemini 3.1 Pro | Top-1 | 77% | 77% | +0.0 (−8.8 to +8.8) | 3 / 3 | 1.000 | 77% → 77% | +0.3 (−5.6 to +5.9) |
| Gemini 3.1 Pro | Top-3 | 88% | 90% | +1.6 (−4.5 to +8.3) | 0 / 1 | 1.000 | 86% → 88% | |
| GPT-5.5 | Top-1 | 75% | 74% | −1.6 (−9.8 to +6.5) | 3 / 2 | 1.000 | 73% → 74% | +0.3 (−4.6 to +5.9) |
| GPT-5.5 | Top-3 | 88% | 87% | −1.6 (−8.1 to +4.4) | 1 / 0 | 1.000 | 86% → 84% | |
| Nemotron-3 Ultra (OpenRouter) | Top-1 | 69% | 72% | +3.3 (−4.0 to +10.7) | 1 / 3 | 0.625 | 69% → 68% | −1.0 (−5.9 to +3.9) |
| Nemotron-3 Ultra (OpenRouter) | Top-3 | 79% | 82% | +3.3 (−2.9 to +10.0) | 0 / 2 | 0.500 | 79% → 78% | |

n = 61 cases, 5 runs per history. Majority-vote differences use Newcombe paired intervals and exact McNemar tests; run-level differences use a case bootstrap of the per-case share of correct runs (10 000 resamples). Nemotron-3 Ultra was rerun on both versions through OpenRouter because its original host was no longer available (original accuracy there, 69%; main benchmark, 70%).

**Free-recall probe.** Given only the book title and a case number, Claude Fable 5, GPT-5.5, and Nemotron-3 Ultra declined to reproduce all 61 histories, and Gemini 3.1 Pro declined 57. No output shared more than 4 consecutive words with the true history. Asked for the diagnosis, the models were correct no more often than expected by chance: Claude Fable 5, 0 of 2 answers (0.2 expected; 59 declined); Gemini 3.1 Pro, 2 of 60 (1.8); GPT-5.5, 3 of 60 (2.6); and Nemotron-3 Ultra, 2 of 55 (1.3). The chance rate was estimated by matching each answer against the reference diagnoses of the other cases.

### Supplementary Note 1. Detailed Results

#### Models vs subspecialist clinicians

Every leading model exceeded all 5 clinicians numerically; Supplementary Table 2 gives each configuration’s difference from the best clinician (35 of 61 [57.4%]) for top-1 and top-3 accuracy. On top-1, the difference was 23.0 percentage points for Claude Fable 5 (95% CI, 8.2 to 36.4; 18 vs 4 discordant cases), 19.7 for Gemini 3.1 Pro (5.5 to 32.8; 16 vs 4), 18.0 for GPT-5.5 (3.4 to 31.6; 16 vs 5), 16.4 for GPT-5.6 Terra (1.3 to 30.4; 16 vs 6), 13.1 for GPT-5.6 Sol and for Nemotron-3 Ultra (−1.3 to 26.7; 14 vs 6 each), 9.8 for Claude Opus 4.8 (−2.3 to 21.5; 10 vs 4), and 8.2 for Grok 4.3 and for Claude Sonnet 5 (−7.3 to 23.1; 14 vs 9 each). Against each of the other 4 clinicians, the lower confidence limit for every one of these models was at least 2.7 percentage points. On top-3, Claude Fable 5 (91.8%) exceeded the best clinician (72.1%) by 19.7 percentage points (7.1 to 32.2). The best locally served open-weight model, GPT-OSS-120B (50.8%), differed from the best clinician by −6.6 percentage points (−20.5 to 7.9). Inter-rater spread was wide (41.0% to 57.4%), and the union of the 5 clinicians answered 50 of 61 cases correctly (82%), indicating that the textbook diagnosis was usually attainable from the history by at least one subspecialist. The panel included fellows and attendings, and the model–human gap held across the whole panel.

#### The model–clinician gap is concentrated in the rarest and most contested cases

Stratifying by the casebook’s 5 parts localized the model–clinician gap largely to the 2 hardest parts (cases 26-61) (Supplementary Fig. 7). On the tutorial, common-disease, and multiple-diagnosis cases (cases 1–25), the closed frontier models and the clinicians were close (mean top-1 70.5% vs 55.2%; gap, 15.3 percentage points), whereas on the unusual-disease and clinical-controversy cases (cases 26–61) the gap widened to 31.2 points (72.9% vs 41.7%). The divergence was driven by the clinicians falling away, not by the models: the closed models held their accuracy essentially unchanged across the split, while the clinicians fell by 14 points. The difference in gaps was 16.0 percentage points (95% CI, 0.7 to 31.1). The fall was steepest on the 6 clinical-controversy cases, where the clinicians averaged 13% against the closed models’ 63%. By contrast, the gap between the closed models and the large (≥100B-parameter) open-weight models changed less between strata (12.0 vs 17.7 points; difference, 5.7; 95% CI, −6.0 to 17.4), consistent with a roughly uniform capability difference rather than a rarity-specific one.

Model by model, the differences from the best clinician were small and imprecise on cases 1–25 and large on cases 26–61: Claude Fable 5, 12.0 (95% CI, −10.1 to 33.0) vs 30.6 (10.2 to 47.5); Gemini 3.1 Pro, −4.0 (−25.0 to 17.5) vs 36.1 (18.4 to 50.8); GPT-5.5, 4.0 (−17.8 to 25.4) vs 27.8 (8.0 to 44.6); Claude Opus 4.8, −8.0 (−27.3 to 12.1) vs 22.2 (7.3 to 35.4); and Nemotron-3 Ultra, −4.0 (−27.3 to 19.9) vs 25.0 (7.5 to 40.1). Claude Opus 4.8 and Nemotron-3 Ultra, whose all-case differences were imprecise, therefore showed clear differences on the harder stratum, because the all-case comparison averages in an easier stratum on which models and clinicians are close. The individual parts are small (Parts II, IV and VI contain 6 cases each), so the per-part estimates in Supplementary Fig. 7 are descriptive. The same pattern was present for top-3 accuracy (difference in gaps, 12.6 percentage points; 95% CI, −0.7 to 26.1).

**Results by casebook part.** Mean top-1 accuracy for Claude Fable 5, the closed models, and the clinicians was 83%, 81%, and 53% on the tutorial cases (n = 6); 85%, 62%, and 51% on the common-disease cases (n = 13); 83%, 79%, and 67% on the multiple-diagnosis cases (n = 6); 80%, 75%, and 47% on the unusual-disease cases (n = 30); and 67%, 63%, and 13% on the clinical-controversy cases (n = 6). With assistance, the clinicians’ pooled accuracy rose from 50% to 88%, 50% to 63%, 67% to 75%, 49% to 72%, and 17% to 58% in the same parts. On the 15 cases with more than 1 acceptable diagnosis, Claude Fable 5 scored 93% and the clinicians 63%; on the 46 single-diagnosis cases, 76% and 42%. These per-part estimates rest on small numbers and are descriptive.

**Sensitivity analysis excluding cases that no rater solved.** Six cases (21, 31, 49, 50, 55, and 57) were diagnosed correctly by neither Claude Fable 5 nor any clinician, before or after assistance; 5 of them (all but case 49) were also missed by every one of the 34 model configurations. Excluding these 6 cases (n = 55), Claude Fable 5 was correct for 49 of 55 (89.1%) versus a clinician mean of 52.4% (difference, 36.7 percentage points; 95% CI, 26.5 to 46.9; case bootstrap, 20 000 resamples). In the assistance study, the clinicians’ pooled top-1 accuracy rose from 117 of 220 (53.2%) to 173 of 220 (78.6%) rater-cases (difference, 25.5 percentage points; 95% CI, 17.3 to 33.2; case bootstrap). The excluded cases had no correct answers before or after assistance, so the counts of corrected and worsened answers are unchanged. The direction and approximate size of every headline comparison were therefore not driven by unsolvable cases. This analysis was post hoc.

#### Closed vs open models

Within the leading group, Claude Fable 5’s differences from Gemini 3.1 Pro (3.3 percentage points; 95% CI, −6.6 to 13.2), GPT-5.5 (4.9; −3.2 to 13.3), and GPT-5.6 Terra (6.6; −2.0 to 15.4) were small and imprecise; its leads over GPT-5.6 Sol (9.8; 0.4 to 19.5), Claude Opus 4.8 (13.1; 1.9 to 24.2), and Claude Sonnet 5 and Grok 4.3 (14.8 each; 3.2 to 26.1) were larger. Nemotron-3 Ultra (70.5%) trailed Claude Fable 5 by 9.8 points (−20.4 to 0.6) and was within a few points of Claude Opus 4.8 (3.3; −8.2 to 14.7), Claude Sonnet 5 (4.9; −6.1 to 15.8), Grok 4.3 (4.9; −4.1 to 13.9), GPT-5.5 (−4.9; −16.0 to 6.2), and Gemini 3.1 Pro (−6.6; −16.2 to 3.0). GPT-5.5’s leads over the largest hosted open-weight models were 16.4 points over Kimi K2.6 (3.6 to 28.4), 9.8 over DeepSeek-V4 Pro (−1.5 to 21.0), and 8.2 over GLM-5.2 (−2.8 to 19.0). Against the locally served open-weight model closest to each, the leads of Claude Fable 5 (26.2; 13.5 to 37.9), Gemini 3.1 Pro (23.0; 9.9 to 34.9), GPT-5.5 (21.3; 8.5 to 33.1), GPT-5.6 Terra (19.7; 7.2 to 31.3), and GPT-5.6 Sol (16.4; 4.5 to 27.5) had lower confidence limits above 4 points, whereas those of Claude Opus 4.8 (13.1; 1.1 to 24.5), Claude Sonnet 5 (11.5; −1.8 to 24.1), and Grok 4.3 (13.1; −2.7 to 27.9) were less precise.

#### Reasoning improves accuracy

For Qwen3.6-35B, the identical weights improved from 37.7% (no-think) to 54.1% (think), 13 cases gained and 3 lost (difference, 16.4 percentage points; 95% CI, 3.7 to 28.1). For the DeepSeek-R1-70B distill, enabling thinking raised top-1 from 39.3% to 52.5% (and top-3 from 50.8% to 63.9%), 10 cases gained against 2 lost (13.1; 2.0 to 23.6); this difference was smaller under automated grading and grew once the models’ terminology was adjudicated. In thinking mode the R1 distillation was close to the dense Llama 3.3-70B (8.2; −1.7 to 17.7) and the other local reasoning models (GPT-OSS-120B, 1.6; −11.6 to 14.8; Qwen3.6-thinking, −1.6; −13.3 to 10.1).

#### Medical fine-tuning conferred no advantage

The medical fine-tune MedGemma-27B (32.8%) was 3.3 percentage points below its base model Gemma-2-27B (36.1%; 95% CI, −16.9 to 10.5) and 6.6 points below a comparably sized general model, Qwen2.5-32B (39.3%; −17.7 to 4.8). MedGemma is optimized for medical imaging, which this text-only task does not exercise.

#### No evidence of contamination

The guided verbatim-continuation probe found zero case-specific recall of the source text across all 30 probed model configurations (mean and maximum true-containment of 0.000; longest verbatim run ≤10 words, matched equally by control continuations and attributable to generic clinical boilerplate). Apparent accuracy therefore does not appear to be explained by verbatim memorization of the 2010 casebook, although this probe tests reproduction of prose rather than latent case-to-diagnosis associations.

#### Automated grading systematically understated the models

Clinician adjudication changed the results in one direction almost exclusively. Relative to the automated pipeline, review gained 64 majority (model, case) cells on top-1 and lost only 2 (net +62; top-3 net +79). The audit of correct scores that rested on the LLM judge's call (211 predictions carrying 474 cells, reviewed specifically for overcrediting) removed just those 2 cells, so the judge was not awarding credit it should not have. Essentially every grading error ran the other way, withholding credit that was due.

The cause is a vocabulary mismatch rather than a clinical one: the 2010 answer key has no term for diagnoses named after it. Models answering persistent postural-perceptual dizziness or its former name, chronic subjective dizziness; post-concussion syndrome; or vestibular paroxysmia (the modern Bárány term for what the key calls vascular cross-compression of the eighth nerve) were scored incorrect for using current terminology. The automated judge compounded this by treating synonymous strings inconsistently, crediting “post-concussive syndrome” while denying “post-concussion syndrome,” and by emitting labels outside the 48-item vocabulary that could never match a key. Because the errors are concentrated in models fluent in post-2010 nosology, which are disproportionately the newest and strongest, judge-only grading both depresses absolute accuracy and distorts the ranking. This is a property of benchmarking against a dated reference standard, not of the models, and it is why clinician adjudication is the primary reported analysis rather than a robustness check.

#### Accuracy scales with total, but not active, parameters

Across the open-weight models ($n = 24$), top-1 accuracy correlated strongly with total parameter count (Spearman $\rho = 0.88$; 95% CI, 0.71 to 0.95) but only moderately with active per-token parameters ($\rho = 0.49$; 0.09 to 0.76; Fig. 5 in the main article and Supplementary Figs. 8 and 9). The trillion-parameter mixture-of-experts cloud models are the most accurate open systems yet activate only 32–55B parameters per token (comparable to the 70B dense models they outrank), so on the active-parameter axis the relationship largely collapses, and reasoning-optimized experts with very small active budgets (Qwen3.6-A3B at 3B active, GPT-OSS-120B at 5.1B) sit well above trend. A matched comparison isolates the effect of total size: Llama 4 Maverick and Llama 4 Scout share 17B active parameters, yet Maverick (400B total, 49.2%) outperformed Scout (109B total, 36.1%) by 13.1 percentage points (2.0 to 23.6). The total-parameter relationship is confounded with training generation (the largest models are also the newest and best trained), so this is an observational association, not evidence of a causal scaling law.

#### Showing clinicians the model’s diagnosis raised their accuracy

Pooled over the 4 clinicians, top-1 accuracy rose from 48.0% to 70.9% (61 of 244 rater-cases corrected and 5 made worse; difference, 23.0 percentage points; 95% CI, 16.9 to 28.7) and top-3 from 63.1% to 79.9% (42 vs 1; 16.8; 11.9 to 21.7; Supplementary Fig. 1). Each clinician improved: from 45.9% to 73.8% (27.9; 14.8 to 39.4), 47.5% to 63.9% (16.4; 4.5 to 27.4), 57.4% to 73.8% (16.4; 5.5 to 26.8), and 41.0% to 72.1% (31.1; 17.6 to 42.8) (Supplementary Fig. 2). Claude Fable 5 alone scored 80.3% on the same cases, so seeing its top-1 diagnosis closed roughly 70% of the gap between the unaided clinicians and the model, without closing it entirely.

The model’s own top-1 was correct on 50 of the 61 cases. On the 200 rater-cases where it was correct, the clinicians adopted its label 76% of the time (151 of 200; 95% CI, 69% to 81%), corrected 57 of their own errors, and were moved off a correct answer only once in 109; accuracy in this stratum rose from 54.5% to 82.5% (28.0; 21.4 to 34.3). On the 44 rater-cases where the model was incorrect, they adopted its label 16% of the time (7 of 44; 95% CI, 8% to 29%), and 4 of the 8 answers they had already identified correctly became incorrect. That stratum is the internal control for a plain second look, and it moved almost nothing: the clinicians corrected only 4 of their own 36 errors there, and accuracy was 18% before and after (0.0; −13.8 to 13.8). The assistance effect therefore survives its own control nearly intact (Supplementary Fig. 5). Among the cases the clinician had incorrect, a correct model raised the proportion ending correct by 51.5 percentage points over an incorrect one (63% vs 11%; 34.0 to 62.9); among the cases they already had correct, by 49.1 points (99% vs 50%; 20.3 to 77.6), although that second contrast rests on only the 8 rater-cases in which the clinician was correct and the model incorrect.

Confidence in the top-1 rose from 3.35 to 3.79 on the 5-point scale (difference, 0.43; 95% CI, 0.31 to 0.56); for the individual clinicians the changes were 0.21 (−0.06 to 0.48), 0.67 (0.44 to 0.90), 0.15 (−0.04 to 0.33), and 0.70 (0.39 to 1.02). It did not buy better self-assessment: confidence separated the clinicians’ correct answers from their incorrect ones to a similar degree before and after (resolution 0.64 vs 0.59; change −0.04; −0.34 to 0.25; Fig. 3b and 3c in the main article). By outcome, confidence rose by 0.27 (0.05 to 0.49; $n = 66$) on cases that stayed incorrect, 0.48 (0.18 to 0.77; $n = 61$) on cases that were corrected, 0.54 (0.35 to 0.72; $n = 112$) on cases that stayed correct, and −0.20 (−1.24 to 0.84; $n = 5$) on the 5 made worse (Supplementary Fig. 3).

What prior confidence did predict was revision rather than correctness: a top-1 the clinician had rated 1–3 was revised on 60% of rater-cases (75 of 125) against 31% of those rated 4–5 (37 of 119; difference, 28.9 percentage points; 16.5 to 40.1; Spearman $\rho = -0.26$; −0.37 to −0.13; Supplementary Fig. 4). Much of that association is compositional, however, because confidence also predicted correctness: holding the clinician’s initial answer fixed, $\rho = -0.13$ (−0.31 to 0.05) among answers that were already correct and $\rho = -0.14$ (−0.31 to 0.03) among those that were incorrect. What predicted revision was chiefly having been incorrect: 52% to 86% of incorrect initial answers were revised at every confidence level, against 0% to

33% of correct ones (Supplementary Fig. 5). With 4 raters, all of whom had answered these cases before, this is a preliminary result.

#### Supplementary Note 2. Extended Limitations

##### Limitations

- **Grading depends on clinical judgment calls.** Accuracy figures are clinician-adjudicated, which is a strength over automated grading but introduces a single adjudicator's nosological judgment. Several rulings are defensible rather than certain. The most consequential were treating persistent postural-perceptual dizziness (and its former name, chronic subjective dizziness) as the key's “nonspecific vestibulopathy,” and post-concussion syndrome as mild traumatic brain injury but not as labyrinthine concussion. Rulings were made per clinical concept (on the prediction string, not on any one model's answer) and applied uniformly to every arm, so a given phrasing is scored identically wherever it appears. The adjudication was not blinded, however: the review interface displayed which models had produced each string, so an unconscious bias toward or against particular systems cannot be excluded. The adjudication was not replicated by a second, blinded clinician, and the canonical-label and synonym groupings were not independently reviewed.
- **Reference standard and incomplete histories.** The textbook diagnosis is the sole reference standard. Because the histories deliberately omit examination, testing, and follow-up, the true diagnosis is not always recoverable from the text; this ceiling applies identically to models and humans, but caps absolute accuracy for all.
- **Author overlap with the source material.** Two authors (J.M.F. and S.L.W.) wrote the casebook from which the case histories and reference diagnoses were drawn. Neither served as a rater, but readers should weigh their involvement in interpreting the results, and the reference standard reflects their diagnostic framing.
- **Diagnosis from a finished history, not history-taking.** Models and clinicians were given a complete, expert-written narrative. The study therefore does not test whether a model can elicit and organize a dizzy history from a patient, a step that limits diagnosis in practice, and textbook vignettes with answer keys do not reproduce the inconsistency and incompleteness of histories obtained in clinic.[1]
- **Human baseline is small and single-pass.** Five subspecialist clinicians answered once ($n = 1$ per rater), so the baseline is single-response rather than majority-vote scored. The panel was small and included 2 fellows. The model–human gap held across the whole panel, including its 3 attendings, so it is not obviously an artifact of trainee-level comparators; nonetheless, a larger panel of attendings with repeat scoring would give a more precise human comparator.
- **Assistance study is preliminary and partly confounded.** Four of the 5 clinicians took part, and all of them had answered these same cases before, so the post-exposure arm carries a second-look effect that the pre-exposure arm does not; the model-incorrect stratum bounds that effect but does not remove it from the pooled estimate. The clinicians were shown a single model's top-1 label with no differential, no confidence and no reasoning, so the result speaks to that specific presentation rather than to AI-assisted diagnosis in general, and the order of exposure was fixed rather than counterbalanced. Pooling 244 rater-cases across 4 raters ignores within-rater clustering, so the pooled intervals are optimistic; the per-rater intervals (Supplementary Fig. 2) show the between-clinician spread.
- Contamination caveat. The corpus is from a 2010 textbook likely present in training data. The verbatim probe rules out reproduction of the prose, the free-recall probe found no recall of cases from their number, and rewritten histories gave similar accuracy (Supplementary Table 5), but these tests cannot exclude every form of memorization, such as associations that survive rewording.
- **Scale association is confounded.** The strong total-parameter correlation is entangled with training recency (the largest models are also the newest), so it is observational, not a causal scaling law.
- **Reasoning state not held constant across closed models.** Each closed model ran at its provider’s default reasoning behavior rather than a fixed setting, and these defaults differ (see Methods). Notably, among the Anthropic models Claude Fable 5 and Claude Sonnet 5 were evaluated with adaptive thinking active while Claude Opus 4.8 was not, and Gemini 3.1 Pro defaulted to its highest

thinking level. Between-model differences therefore reflect a combination of model and reasoning configuration, not model capability alone; the Fable 5–Opus 4.8 difference (13.1 percentage points; 95% CI, 1.9 to 24.2) may partly reflect this.

- **Sampling temperature not fully constant.** Five models (the three Claude models, GPT-5.6 Sol and GPT-5.6 Terra) reject a custom temperature and sampled at their provider default of 1.0, while all others ran at 0.7 (see Methods). This is an API constraint that cannot be equalized. Self-consistency checks give no indication that it drives the ranking, but it is not a controlled variable.
- **Small sample.** With 61 cases the Wilson intervals are wide and many pairwise comparisons among mid-ranked models and raters are compatible with both no difference and meaningful differences, including several model–rater comparisons that are numerically large but whose lower confidence limits fall below zero against the strongest rater. No interval is adjusted for multiple comparisons. The difficulty-stratified analysis partitions the same 61 cases further (25 vs 36), so its per-part estimates (especially for the 3 parts with only 6 cases each) are imprecise and are reported descriptively; only the pre-specified 2-stratum contrast is reported as a primary estimate, and it too rests on a single 61-case corpus.
- **Single prompt, single modality.** Results reflect one prompt format and text-only input; prompt sensitivity and multimodal (e.g., audiogram/imaging) inputs were not tested. Gemma 4-31B additionally ran under a known-imperfect quantized template.

#### Supplementary Note 3. Illustrative Case History

*This history was written for this article to show the format and level of detail of the casebook histories. It is not taken from the casebook, and no model or clinician saw it. The casebook text is not reproduced, under the terms of the publisher’s license.*

A 58-year-old retired schoolteacher reports 3 weeks of brief spinning when she lies down in bed, rolls onto her left side, or tips her head back to look at a high shelf. Each spell lasts less than a minute and is followed by mild queasiness. Between spells she feels slightly off balance when walking quickly, but she has no hearing loss, ringing, ear fullness, headache, double vision, numbness, or weakness. She first noticed the spells the morning after a long dental procedure during which she lay back in the chair with her head extended. Her medical history includes osteopenia and well-controlled hypothyroidism. She takes levothyroxine and calcium. There is no family history of migraine or balance disorders.
